# NKTR Is a Novel Splicing Factor Underlying a Syndromic Neurodevelopmental Disorder

**DOI:** 10.64898/2026.12.19.26370651

**Authors:** Xinmei Wen, Xiyue Zhang, Ruxing Zhou, Yilai Han, Simin Li, Zhen Li, Natasha Brown, Lyndon Gallacher, Lynn Pais, Ingrid Bader, Johannes A. Mayr, René G. Feichtinger, Alban Ziegler, Clément Prouteau, Marine Tessarech, Reza Maroofian, Henry Houlden, Fatima Rahman, Shazia Maqbool, Nour Elkhateeb, Mona Samaha, Jiamei Lan, Yan Liang, Jiahao Chen, Di Liu, Fei Wang, Yuwei Da, Maha S. Zaki, Joseph G. Gleeson, Junwei Hao, Guoliang Chai

## Abstract

Alternative pre-mRNA splicing is a fundamental mechanism of gene regulation that shapes transcript diversity and cellular function across tissues. Its regulation is particularly dynamic during brain development, yet the factors controlling this process and their contributions to human disease remain incompletely understood. Here, we identified biallelic variants in natural killer cell triggering receptor (*NKTR*) in seven individuals from seven unrelated families presenting with a syndromic neurodevelopmental disorder characterized by microcephaly, developmental delay and craniofacial dysmorphism, accompanied by variable multisystem abnormalities. Although NKTR was previously proposed to function as a cell-surface receptor, we found that it localizes predominantly to the nucleus and associates with multiple spliceosomal complexes and SR-related splicing factors. Constitutive and neural lineage-specific deletion of *Nktr* reduced brain volume in mice, while human cortical organoids lacking *NKTR* exhibited impaired growth, reduced neural progenitor proliferation, and diminished neuronal production. Transcriptome-wide analyses of *NKTR*-deficient human cortical organoids, HEK293T cells and mouse brain revealed widespread alternative splicing abnormalities, predominantly involving exon skipping. Re-expression of NKTR restored selected splicing events, and an AMBN minigene assay further supported a role for NKTR in exon inclusion. Together, these findings establish NKTR as a previously unrecognized nuclear splicing factor and identify biallelic *NKTR* variants as a cause of a syndromic neurodevelopmental disorder.

## Introduction

Alternative pre-mRNA splicing (AS) enables a single gene to give rise to functionally distinct transcript isoforms at different stages of development (Lee and Rio, 2015; Nilsen and Graveley, 2010; Rogalska et al., 2023). Through cassette exon inclusion or skipping, mutually exclusive exon selection, alternative 5′ or 3′ splice-site usage, and intron retention, AS can alter mRNA stability, protein domain composition, and subcellular localization (Marasco and Kornblihtt, 2023). Across mammalian organs, developmentally regulated splicing events are particularly abundant in the brain and show greater evolutionary conservation than events that remain stable throughout development (Irimia et al., 2014; Mazin et al., 2021). In the developing cerebral cortex, stage-dependent changes in exon usage accompany the differentiation of neural progenitors into neurons, the growth of axons and the maturation of synapses (Garcia-Cabau et al., 2025; Weyn-Vanhentenryck et al., 2018; Zhang et al., 2019; Zhang et al., 2016).

These developmental splicing programs are orchestrated by trans-acting splicing factors that recognize cis-regulatory RNA sequences and coordinate spliceosome assembly (Lee and Rio, 2015; Rogalska et al., 2023). Canonical serine/arginine-rich (SR) proteins contain RNA recognition motifs (RRMs) that bind pre-mRNA and arginine/serine-rich (RS) domains that facilitate splice-site recognition and spliceosome assembly (Chen and Manley, 2009; Shepard and Hertel, 2009). Several splicing regulators have established roles in neural development. PTBP1, RBFOX proteins and the SR-related factor SRRM4 regulate developmentally controlled splicing programs that contribute to neural progenitor maintenance, neuronal differentiation and neuronal maturation (Quesnel-Vallieres et al., 2016; Raj et al., 2011; Zhang et al., 2016). Disruption of splicing regulators can also cause human neurodevelopmental disorders, as illustrated by de novo frameshift variants in *NOVA2* and heterozygous loss-of-function variants in *SRRM2* (Cuinat et al., 2022; Mattioli et al., 2020). In addition, we previously linked syndromic microcephaly to biallelic variants in *FRA10AC1*, *PPIL1*, or *PRP17*, which encode spliceosomal proteins (Chai et al., 2021b; von Elsner et al., 2022). Notably, the cyclophilin PPIL1 catalyzes prolyl isomerization of PRP17, yet mice expressing catalytically inactive PPIL1 did not develop microcephaly or exhibit detectable splicing defects (Chai et al., 2021b), suggesting that the developmental functions of cyclophilin-family proteins may extend beyond their canonical enzymatic activities.

Natural killer cell triggering receptor (NKTR) is a cyclophilin-family protein originally proposed to function as a cell-surface receptor involved in natural killer (NK) cell mediated tumor recognition (Anderson et al., 1993). Subsequent studies reported antibody-based detection of an NKTR-related antigen on the surface of human lymphocytes and implicated NKTR expression in the NK-like cytotoxic activity of human T cells (Alkhatib et al., 1997; Chambers et al., 1994). However, its subcellular localization and broader molecular functions have remained poorly understood. In addition to its N-terminal cyclophilin peptidyl-prolyl isomerase (PPIase) domain (Anderson et al., 1993; Rinfret et al., 1994), NKTR contains three arginine/serine-rich regions in its C-terminal portion, reminiscent of the RS domains found in splicing regulators (Graveley and Maniatis, 1998; Shepard and Hertel, 2009; Xu et al., 2022). These structural features prompted us to investigate whether NKTR has an unrecognized role in pre-mRNA splicing.

Here, we identified biallelic *NKTR* variants in seven unrelated families affected by a syndromic neurodevelopmental disorder with microcephaly and variable multisystem manifestations. Constitutive and neural lineage-specific deletion of *Nktr* in mice, together with *NKTR*-deficient human cortical organoids, revealed an essential role for NKTR in brain development. Unexpectedly, we found that NKTR localizes predominantly to the nucleus, where it associates with multiple spliceosomal complexes and SR-related splicing factors. Consistent with these findings, NKTR deficiency resulted in widespread alternative splicing abnormalities across human cortical organoids, HEK293T cells, and mouse brain, with exon skipping representing the predominant affected event. Functional validation and rescue experiments further supported a direct role for NKTR in regulating exon inclusion. Notably, the developmental phenotypes associated with NKTR deficiency were independent of its PPIase activity. Our findings establish NKTR as a previously unrecognized nuclear regulator of pre-mRNA splicing and link its deficiency as a cause of syndromic neurodevelopmental disease.

## Results

### Biallelic *NKTR* Variants Underlie a Syndromic Neurodevelopmental Disorder

Exome sequencing of a cohort of individuals with recessive congenital neurological disorders identified homozygous loss-of-function variants in *NKTR* in three probands from three unrelated consanguineous families (Fig. 1A). Through GeneMatcher (Sobreira et al., 2015), we identified four additional affected individuals from four unrelated families carrying homozygous or compound heterozygous *NKTR* variants (Fig. 1A-C). Thus, seven affected individuals from seven unrelated families were included in this study.

**Figure 1.**
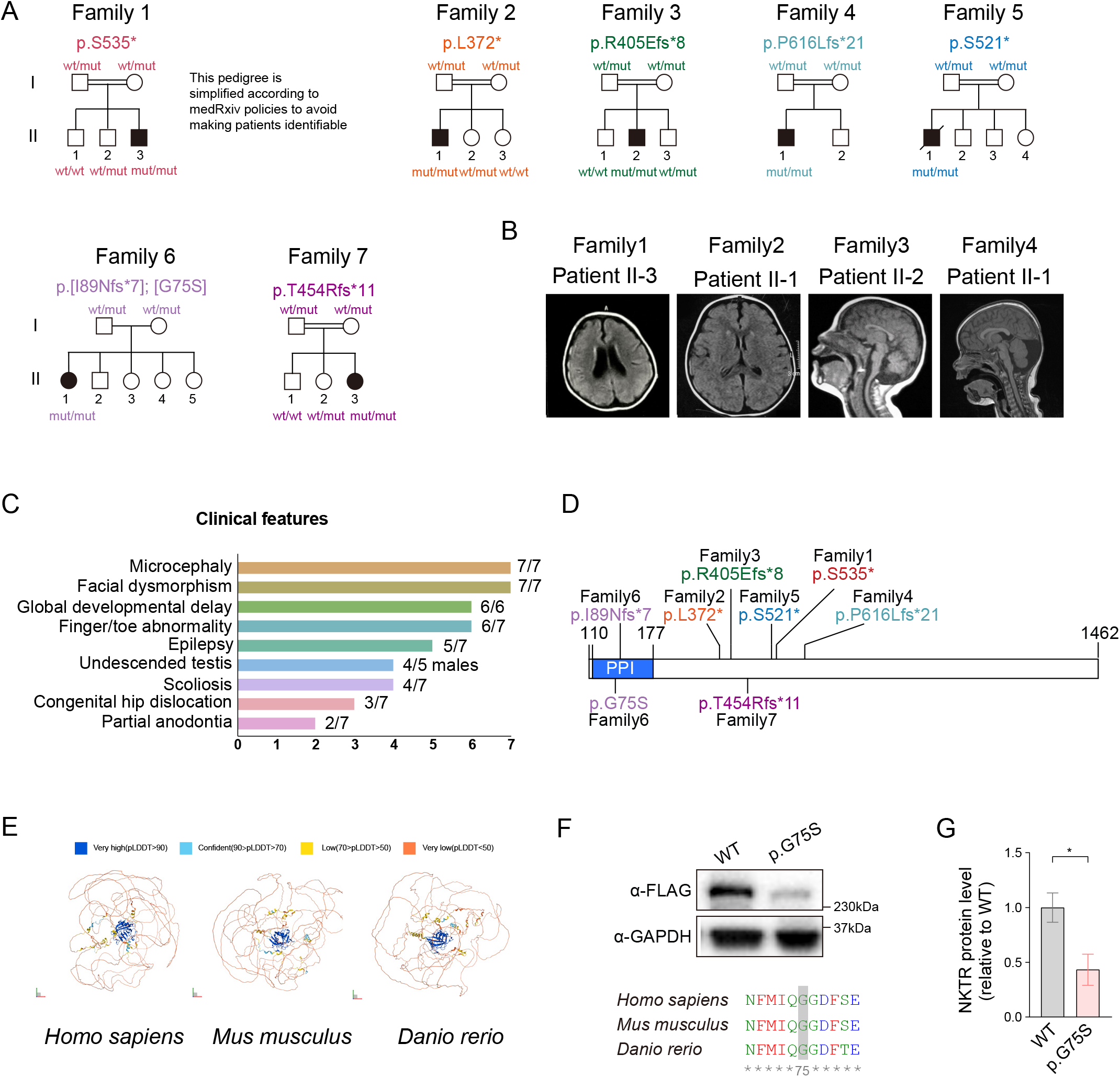
Biallelic *NKTR* variants in seven families with a syndromic neurodevelopmental disorder. **(A)** Pedigrees of seven unrelated families with biallelic *NKTR* variants. Filled symbols indicate affected individuals, double horizontal lines indicate consanguineous unions, and genotypes are shown for tested individuals. Variant nomenclature is based on the *NKTR* reference transcript (RefSeq: NM_005385.4). wt, reference allele; mut, variant allele. In Family 6, mut/mut denotes compound heterozygosity. **(B)** Representative axial and sagittal brain magnetic resonance images (MRI) of affected individuals from Families 1-4. **(C)** Frequency of selected clinical features among the seven affected individuals. Numbers indicate the number of individuals with each feature relative to the number assessed. **(D)** Schematic of NKTR showing the peptidyl-prolyl isomerase (PPI) domain and the positions of the identified variants, colored by family as in (A). **(E)** AlphaFold-predicted structures of NKTR from *Homo sapiens*, *Mus musculus*, and *Danio rerio*, colored by prediction confidence (pLDDT). **(F)** Representative immunoblots of FLAG-tagged wild-type (WT) and p.Gly75Ser (p.G75S) NKTR expressed in HEK293 cells. GAPDH served as a loading control. The sequence alignment below shows the conservation of the region surrounding Gly75 across human, mouse, and zebrafish NKTR; Gly75 is highlighted in gray. **(G)** Quantification of WT and p.Gly75Ser NKTR protein levels, normalized to GAPDH.

Clinical characterization revealed microcephaly in all seven affected individuals (7/7; Fig. 1C). At the most recent evaluation, occipitofrontal circumference (OFC) ranged from −8.5 to −3.4 SD (n = 5), with progressive postnatal deceleration of head growth documented in three individuals. Global developmental delay or intellectual disability was documented in all six individuals with available developmental assessments (6/6), and epilepsy was reported in five of seven individuals (5/7). Behavioral abnormalities, including hyperactivity and autistic features, were reported in all six individuals assessed (6/6). The remaining individual died in infancy, precluding developmental and behavioral assessments. Brain MRI revealed structural abnormalities in five of the six individuals examined. The most frequent findings included corpus callosum hypoplasia or dysplasia, deep or periventricular white matter abnormalities, ventriculomegaly, and a prominent retrocerebellar space. Additional findings included delayed myelination, frontoparietal pachygyria, and mild hypoplasia of the brainstem and cerebellar vermis (Fig. 1B).

Beyond the neurological manifestations, all seven individuals exhibited facial dysmorphism, with variable combinations of downslanting palpebral fissures, sparse eyebrows, a broad or beaked nasal bridge, prominent or low-set ears, and micrognathia with a pointed chin. High-arched palate was reported in four individuals and cleft palate in one. Musculoskeletal abnormalities included finger or toe anomalies (6/7), scoliosis (4/7), and congenital hip dislocation (3/7). Partial anodontia was reported in two individuals. Other findings included optic disc pallor, retinal vascular attenuation, and lymphedema. Genital abnormalities were also prominent among affected males, with undescended testes reported in four of five individuals, alongside variable findings such as micropenis, hypoplastic scrotum, and shawl scrotum (Fig. 1C).

The identified *NKTR* variants segregated with the disease phenotype in a manner consistent with autosomal recessive inheritance (Fig. 1A and Supplementary Fig. 1A). Six individuals carried homozygous variants predicted to cause premature termination of *NKTR* (p.S535*, p.L372*, p.R405Efs*8, p.P616Lfs*21, p.S521*, and p.T454Rfs*11*), whereas one individual carried compound heterozygous variants, p.[I89Nfs7];[G75S] (Fig. 1A,D). NKTR contains a single conserved cyclophilin-type peptidyl-prolyl isomerase (PPIase) domain at its N terminus (Fig. 1D). AlphaFold structural predictions of human, mouse, and zebrafish NKTR revealed a conserved globular N-terminal domain followed by an extensive region of low structural confidence, consistent with a long intrinsically disordered region (IDR) (Fig. 1E). Notably, the p.G75S substitution affects a highly conserved glycine residue within the PPIase domain (Fig. 1F). Expression of this variant in HEK293T cells resulted in markedly reduced NKTR protein abundance compared with wild-type NKTR, suggesting compromised protein stability or expression (Fig. 1F,G). Together, these findings establish biallelic *NKTR* variants as the cause of a previously unrecognized syndromic neurodevelopmental disorder characterized by microcephaly, severe developmental impairment, craniofacial dysmorphism, and variable multisystem developmental abnormalities.

### Loss of *Nktr* in Mice Recapitulates Core Neurological Features of the Human Disorder

Given the multisystem manifestations observed in affected individuals, we examined the tissue expression profile of *NKTR* and found that it is broadly expressed across human tissues (Supplementary Fig. 1B). To investigate the pathogenic consequences of NKTR deficiency *in vivo*, we generated constitutive *Nktr* knockout (*Nktr*⁻/⁻) mice through germline deletion of the floxed *Nktr* allele. *Nktr⁻/⁻* mice were born at the expected Mendelian ratios but exhibited postnatal growth retardation in both sexes, with reduced body weight persisting into adulthood (Fig. 2A–D). Consistent with the microcephaly observed in affected individuals, MRI at eight weeks of age revealed a significant reduction in total brain volume in *Nktr⁻/⁻* mice, whereas heterozygous littermates showed no significant difference from wild-type (WT) controls (Fig. 2E,F). To determine whether the reduced brain volume resulted from NKTR deficiency within neural lineages, we generated neural lineage-specific conditional knockout mice (*Nestin-Cre; Nktr^fl/fl^*). These mice exhibited a reduction in brain volume comparable to that observed in constitutive *Nktr*⁻/⁻ mice (Fig. 2E,F), demonstrating that loss of NKTR in neural lineages is sufficient to reproduce the reduction in brain volume.

**Figure 2.**
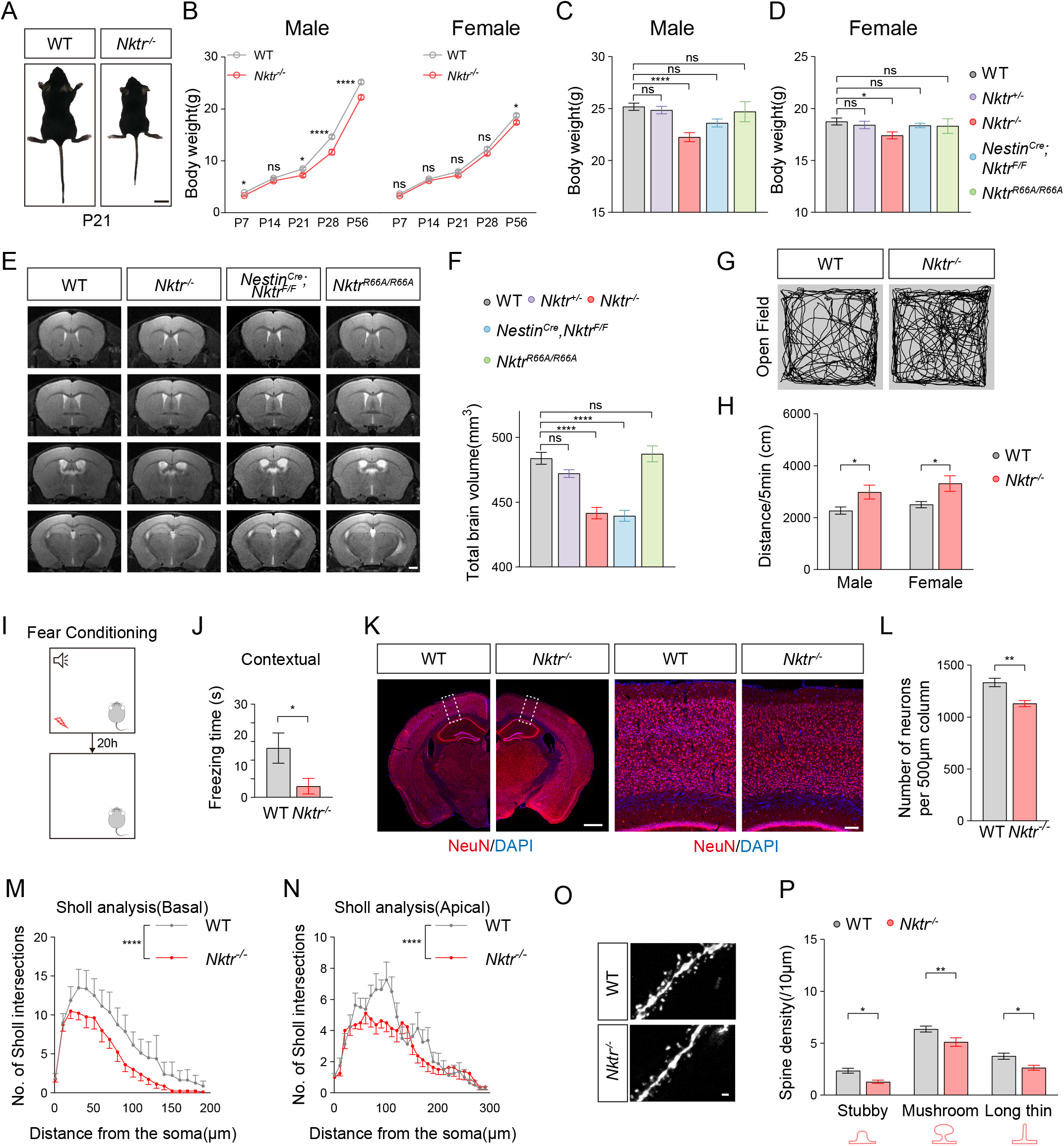
Loss of *Nktr* in mice recapitulates core features of NKTR-associated human disorder. **(A)** Representative images of a WT mouse and an *Nktr* ^−/−^ littermate at postnatal day 21 (P21). Scale bar, 1 cm. **(B)** Body weight trajectories of male and female WT and *Nktr* ^−/−^ mice from P7 to P56. **(C, D)** Body weights of male (C) and female (D) mice of the indicated genotypes, including constitutive knockouts, neural lineage-specific knockouts (*Nestin*-Cre; *Nktr*^fl/fl^), and homozygous p.R66A knock-in mice (*Nktr*^R66A/R66A^). **(E, F)** Representative coronal brain MRI (E) and quantification of total brain volume (F) at eight weeks of age in mice of the indicated genotypes. Scale bar, 1 mm. **(G, H)** Representative locomotor trajectories (G) and quantification of the total distance traveled during the 5-min open-field test (H) in WT and *Nktr*^−/−^ mice. **(I, J)** Schematic of the contextual fear-conditioning paradigm (I) and freezing time during contextual recall 20 h after conditioning (J). **(K, L)** Representative coronal brain sections stained for NeuN (red) and DAPI (blue), with magnified views of the boxed cortical regions (K), and quantification of NeuN-positive neurons per 500-μm-wide cortical column (L). Scale bars, 800 μm (overview) and 100 μm (magnified views). **(M, N)** Sholl analysis of basal (M) and apical (N) dendritic arbors of cortical neurons from WT and *Nktr*^−/−^ mice. **(O, P)** Representative images of cortical dendritic spines (O) and quantification of stubby, mushroom, and long thin spine densities per 10 μm of dendrite (P). Scale bar, 1 μm.

NKTR contains an N-terminal cyclophilin peptidyl-prolyl isomerase (PPIase) domain with previously demonstrated enzymatic activity *in vitro* (Davis et al., 2010; Rinfret et al., 1994). To determine whether this activity is required for its developmental functions, we generated knock-in mice carrying a catalytically inactivating substitution (p.R66A; *Nktr^R66A/R66A^*) within the PPIase domain (Supplementary Fig. 2A). Unlike *Nktr*⁻/⁻ mice, homozygous *Nktr^R66A/R66A^* mice showed no significant changes in body weight or brain volume compared with WT controls (Fig. 2C–F), indicating that these developmental functions of NKTR are independent of its PPIase activity.

Given the behavioral abnormalities observed in affected individuals, we further characterized the behavioral phenotypes of *Nktr*⁻/⁻ mice. In the open-field test, knockout mice exhibited significantly increased locomotor activity compared with WT littermates in both sexes (Fig. 2G,H), consistent with the hyperactivity reported in patients. In contextual fear conditioning, *Nktr*⁻/⁻ mice showed significantly reduced freezing during contextual recall, suggesting impaired contextual associative memory (Fig. 2I,J). By contrast, no significant differences were detected in the inverted grid test, Y-maze performance, or social preference in the three-chamber test (Supplementary Fig. 2B–E).

To further characterize the neuronal abnormalities associated with reduced brain volume, we examined cortical neuronal populations and morphology. Immunostaining revealed a significant reduction in the number of NeuN-positive cortical neurons, whereas MBP immunostaining showed no significant changes in either MBP-positive area or fluorescence intensity, indicating largely preserved myelination (Fig. 2K,L; Supplementary Fig. 2F–H). Sholl analysis further revealed reduced complexity of both basal and apical dendritic arbors in cortical neurons from *Nktr*⁻/⁻ mice (Fig. 2M,N). Consistently, dendritic spine density was significantly reduced across stubby, mushroom, and long thin spine categories (Fig. 2O,P). Similar abnormalities were observed in hippocampal neurons, which exhibited reduced apical and basal dendritic complexity, accompanied by a selective reduction in mushroom spine density (Supplementary Fig. 2I– K).

We also examined selected extra-neurological phenotypes observed in affected individuals. Histological examination revealed no apparent differences in gross craniofacial morphology between *Nktr*⁻/⁻ and WT mice (Supplementary Fig. 2L). Furthermore, serum testosterone levels, sperm counts, and sperm velocity parameters were comparable between genotypes (Supplementary Fig. 2M–P). Together, these findings demonstrate that NKTR deficiency in mice impairs brain development and recapitulates key neurological features of the human disorder, including reduced brain growth, hyperactivity, and impaired associative memory, accompanied by abnormalities in neuronal architecture. However, the mice showed no overt craniofacial abnormalities, and the reproductive measures assessed were comparable to those of wild-type littermates, highlighting differences in phenotypic manifestations between humans and mice.

### NKTR Deficiency Impairs Human Cortical Organoid Growth and Neuronal Differentiation

To investigate the role of *NKTR* in human cortical development, we generated two independent *NKTR* knockout (KO) induced pluripotent stem cell (iPSC) lines using CRISPR–Cas9-mediated genome editing. Both lines maintained normal karyotypes and expression of pluripotency-associated genes (Supplementary Fig. 3A–C). Human cortical organoids (hCOs) derived from *NKTR* KO iPSCs exhibited impaired growth, with significantly reduced size compared with control organoids from day 13 (D13) through D60 (Fig. 3A–C).

**Figure 3.**
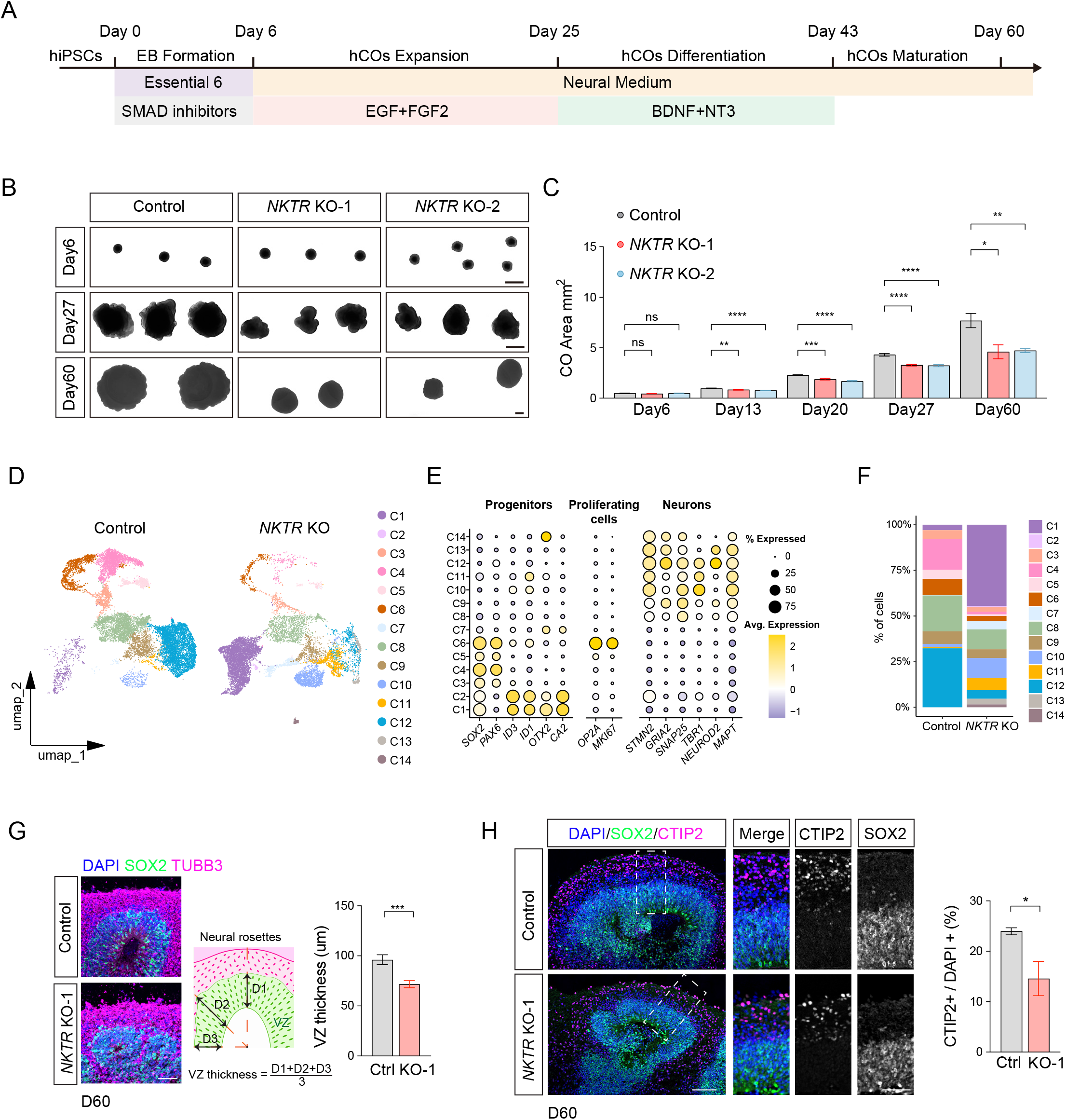
NKTR deficiency recapitulates a microcephaly-like phenotype in human cortical organoids. **(A)** Schematic of the protocol for generating human cortical organoids (hCOs) from control and *NKTR* knockout (KO) human induced pluripotent stem cells (iPSCs), showing the stages of embryoid body (EB) formation, expansion, differentiation, and maturation. **(B, C)** Representative bright-field images of control hCOs and hCOs derived from two independent *NKTR* KO iPSC lines (*NKTR* KO-1 and *NKTR* KO-2) at days 6, 27, and 60 (B), and quantification of organoid cross-sectional area at the indicated time points (C). Scale bar, 1mm. **(D)** Uniform manifold approximation and projection (UMAP) visualization of single-cell RNA-sequencing data from D60 control and *NKTR* KO hCOs, showing 14 transcriptionally defined clusters. Cells are colored by cluster identity. **(E)** Dot plot showing the expression of representative neural progenitor, proliferating, and neuronal markers across the 14 clusters. Dot size indicates the percentage of cells expressing each gene, and dot color indicates scaled average expression. **(F)** Relative proportions of cells assigned to each cluster in control and *NKTR*-KO hCOs. **(G)** Representative immunofluorescence images of day-60 hCOs labeled with DAPI (blue), SOX2 (green), and TUBB3 (magenta), with a schematic and quantification of ventricular zone-like (VZ-like) layer thickness. For each rosette, thickness was measured from the luminal boundary to the outer edge of the continuous SOX2⁺ layer along three directions 45° apart and averaged. Scale bar, 50 μm. **(H)** Representative immunofluorescence images of day-60 hCOs labeled with DAPI (blue), SOX2 (green), and CTIP2 (magenta), with enlarged views of the boxed regions. CTIP2⁺ cells were quantified as a percentage of DAPI⁺ nuclei within 100 × 200 μm radial columns. Scale bars, 100 μm (overview) and 50 μm (magnified views).

To define the cellular basis of impaired organoid development, we performed single-cell RNA sequencing (scRNA-seq) on D60 control and *NKTR* KO hCOs from two independent differentiation batches. Following quality control, 22,962 cells were retained and classified into 14 transcriptionally distinct clusters based on established cell-type markers (Fig. 3D,E; Supplementary Fig. 3D). These included *ID1/ID3*-enriched progenitor-like populations (C1–C2), neural progenitors with radial glial features (C3–C5), cycling progenitors (C6), neuronal populations (C8–C14), and an unassigned population (C7). Comparison of cellular composition revealed a pronounced shift in *NKTR* KO hCOs, characterized by a marked increase in the relative representation of progenitor-like cells, particularly those in cluster C1, accompanied by reductions in radial glia-like progenitors, cycling progenitors, and several neuronal populations (Fig. 3F). Notably, *NKTR* expression was relatively low in progenitor-like populations (C1–C2) but higher in the cell populations whose relative abundance was reduced following NKTR deficiency (Supplementary Fig. 3E). Thus, NKTR deficiency alters neural progenitor states and impairs neuronal production during human cortical organoid development.

We next examined neural progenitor organization and neuronal differentiation in the organoids. *NKTR* KO hCOs showed reduced thickness of ventricular zone (VZ)-like regions and a lower proportion of CTIP2-positive cortical neurons at D60 (Fig. 3G,H). Consistent with these findings, the numbers of PH3-positive and KI67-positive cells, as well as EdU-labeled cells, were significantly reduced in *NKTR* KO organoids (Supplementary Fig. 3F–J), indicating impaired neural progenitor proliferation. Collectively, these findings demonstrate that NKTR loss disrupts human cortical organoid development, characterized by reduced organoid growth, altered cellular composition, decreased neural progenitor proliferation, and impaired neuronal production. These results establish an essential role for *NKTR* in human cortical development and provide a complementary human model of the neurodevelopmental abnormalities associated with biallelic *NKTR* variants.

### NKTR Localizes to the Nucleus and Associates with Multiple Spliceosomal Complexes

Although NKTR was previously proposed to function as a cell-surface receptor involved in natural killer cell-mediated tumor recognition (Alkhatib et al., 1997; Anderson et al., 1993), its subcellular localization and molecular functions have remained poorly understood. Unexpectedly, transient or stable expression of Flag- or GFP-tagged NKTR in HEK293T cells revealed predominant nuclear localization (Fig. 4A; Supplementary Fig. 4A). We further examined the subcellular localization of endogenous NKTR by tyramide signal amplification (TSA)-enhanced immunofluorescence using an anti-NKTR antibody. Consistent with the overexpression results, endogenous NKTR showed predominantly nuclear localization, with markedly reduced signals in *NKTR* KO cells, confirming antibody specificity (Fig. 4B).

**Figure 4.**
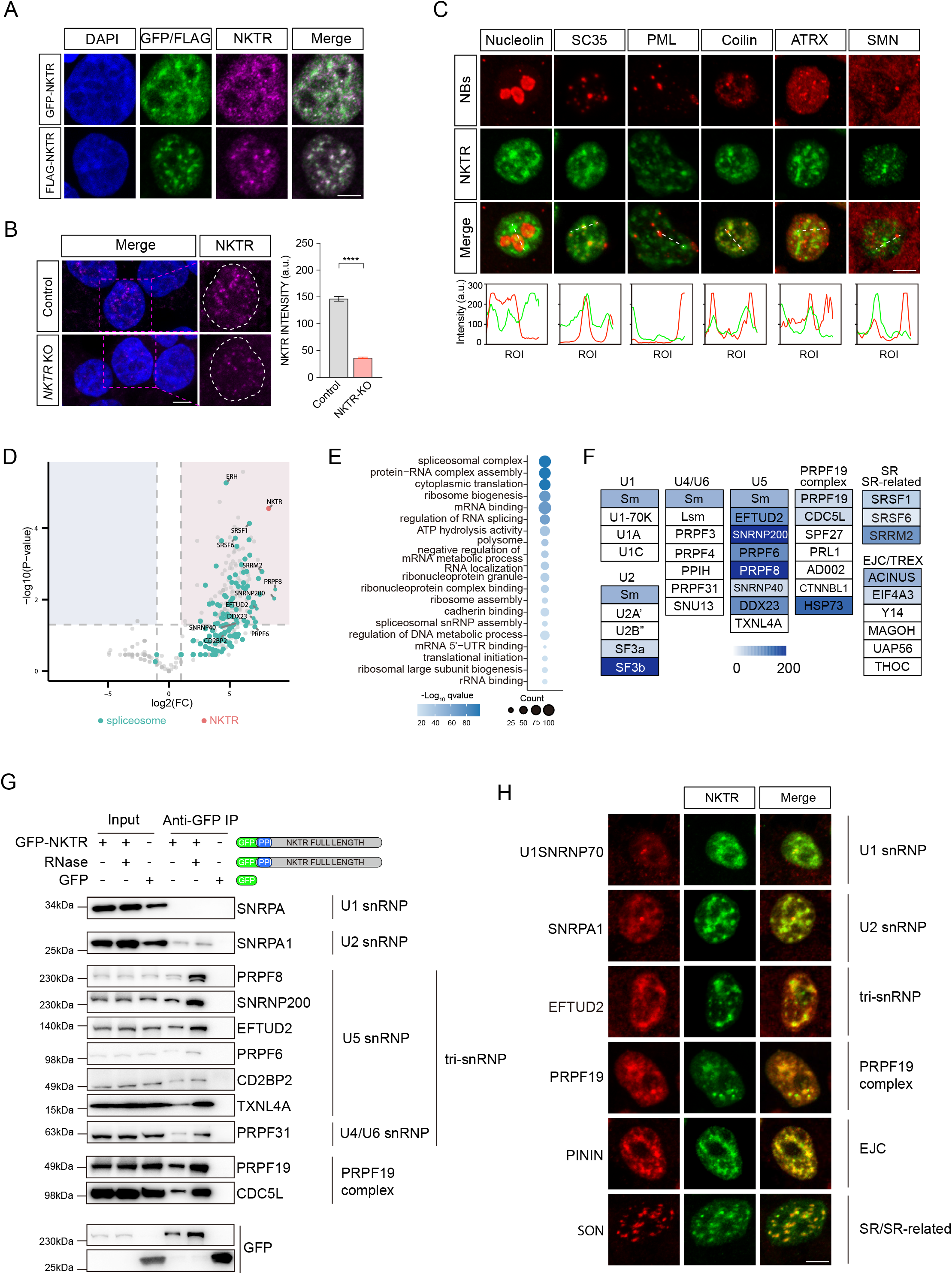
NKTR localizes to splicing-associated nuclear compartments and associates with splicing machinery components. **(A)** Representative immunofluorescence images of HEK293T cells transiently expressing GFP- or FLAG-tagged NKTR, showing predominant nuclear localization and detection of the tagged proteins (green) with an anti-NKTR antibody (magenta). Nuclei were counterstained with DAPI (blue). Scale bar, 5 μm. **(B)** Representative images of endogenous NKTR detected by tyramide signal amplification (TSA)-enhanced immunofluorescence (magenta) in control and *NKTR* KO HEK293T cells, with DAPI counterstaining (blue) and quantification of nuclear NKTR fluorescence intensity. Boxed regions are shown at higher magnification. Scale bar, 5 μm. **(C)** Representative fluorescence images of GFP–NKTR puncta (green) together with markers of nuclear compartments (red), including nucleolin, SC35, PML, coilin, ATRX, and SMN. Fluorescence intensity profiles along the dashed lines in the merged images are shown below. ROI, region of interest; a.u., arbitrary units. Scale bar, 5 μm. **(D)** Volcano plot of immunoprecipitation followed by mass spectrometry (IP–MS) showing differential protein enrichment in GFP-NKTR immunoprecipitates relative to control immunoprecipitates. NKTR and representative spliceosome-associated proteins are highlighted. **(E)** Functional enrichment analysis of NKTR-associated proteins identified by IP–MS. Dot size indicates protein count, and color indicates −log₁₀(q value). **(F)** Distribution of NKTR-associated proteins across spliceosomal subcomplexes (U1, U2, U4/U6, U5, and PRPF19 complex) and other RNA-processing complexes. Blue intensity indicates relative enrichment. EJC, exon junction complex; TREX, transcription-export complex. **(G)** Co-immunoprecipitation of endogenous spliceosomal proteins with GFP-NKTR in HEK293T cells, followed by immunoblotting for the indicated proteins. GFP-NKTR immunoprecipitates prepared with or without RNase treatment are shown alongside GFP-only controls and corresponding inputs. **(H)** Representative immunofluorescence images showing the spatial overlap of GFP-NKTR (green) with components of the U1 snRNP (SNRNP70), U2 snRNP (SNRPA1), tri-snRNP (EFTUD2), PRPF19 complex (PRPF19), exon junction complex-associated factor PININ, and SR-related splicing factor SON (red). Scale bar, 5 μm.

To further characterize the subnuclear distribution of NKTR, we examined its localization relative to established nuclear compartment markers (Fig. 4C). In *NKTR* KO HEK293T cells stably expressing GFP-NKTR, NKTR showed prominent colocalization with SC35 and Coilin, markers of nuclear speckles and Cajal bodies, respectively. Nuclear speckles are enriched in pre-mRNA splicing factors and serve as dynamic hubs for their storage, organization, and recruitment to transcription sites, whereas Cajal bodies support the maturation and assembly of spliceosomal snRNPs. Moderate overlap was observed with ATRX, a chromatin-remodeling factor involved in H3.3 deposition and heterochromatin organization. In contrast, NKTR showed relatively limited overlap with nucleolin, a nucleolar protein involved in rRNA processing and ribosome biogenesis, and little overlap with PML or SMN, which are associated with nuclear bodies involved in genome maintenance and stress responses, and snRNP assembly, respectively. These findings place NKTR within nuclear compartments closely associated with pre-mRNA splicing and suggest a potential role in the regulation of RNA splicing.

To identify molecular partners associated with NKTR, we performed immunoprecipitation coupled with mass spectrometry (IP-MS) using GFP-tagged NKTR and GFP-only controls. Proteomic analysis revealed extensive associations with the RNA splicing machinery, including core spliceosomal components (PRPF8, SNRNP200, and EFTUD2), SR splicing factors (SRSF1 and SRSF6), and the SR-related splicing factor SRRM2 (Fig. 4D; Supplementary Fig. 4B). Gene ontology analysis demonstrated significant enrichment of pathways related to spliceosomal complex assembly, RNA splicing regulation, protein–RNA complex assembly, and mRNA binding (Fig. 4E; Supplementary Fig. 4C). Further classification of the identified proteins according to established spliceosomal subcomplexes revealed associations with multiple components of the U1, U2, U4/U6, U5/tri-snRNP, and PRPF19 complexes, with a preferential enrichment of U5 snRNP components (Fig. 4F; Supplementary Fig. 4C).

We next validated these associations by co-immunoprecipitation. Anti-GFP immunoprecipitation recovered multiple endogenous spliceosomal proteins, including U2 snRNP (SNRPA1), the U5 snRNP/tri-snRNP components PRPF8, SNRNP200, EFTUD2, PRPF6, CD2BP2, and TXNL4A, U4/U6 snRNP/tri-snRNP (PRPF31), as well as components of the PRPF19 complex (PRPF19 and CDC5L) (Fig. 4G). Notably, most of these associations were maintained or even enhanced following RNase treatment, suggesting that NKTR associates with spliceosomal proteins largely independently of RNA-mediated bridging. Consistent with these biochemical findings, immunofluorescence analysis revealed spatial overlap between NKTR and representative components of multiple spliceosomal complexes, including spliceosome-associated snRNAs, U1 snRNP (SNRNP70), U2 snRNP (SNRPA1), tri-snRNP (EFTUD2), the PRPF19 complex (PRPF19), the exon junction complex (PININ), and SR-related proteins (SON) (Fig. 4H; Supplementary Fig. 4D).

Altogether, these findings reveal an unexpected nuclear localization of NKTR, its preferential localization to splicing-associated nuclear compartments, and its extensive interactions with multiple components of the spliceosomal machinery, suggesting a previously unrecognized role for NKTR in pre-mRNA splicing regulation.

### NKTR Deficiency Disrupts Alternative Splicing of Neurodevelopment-Related Genes

Given the extensive association of NKTR with the RNA splicing machinery, we next investigated whether NKTR inactivation affects alternative pre-mRNA splicing. Transcriptome-wide analysis of D30 hCOs identified 156,790 alternative splicing (AS) events, of which 2,636 were significantly altered following *NKTR* loss (FDR ≤ 5% and |ΔPSI| > 10%; Fig. 5A). Skipped exon (SE) events constituted the predominant category, accounting for 1,776 events (67.4%), followed by mutually exclusive exons, retained introns, and alternative 3′ and 5′ splice sites. Notably, among the significantly altered SE events, increased exon skipping was more frequent than increased exon inclusion (1,058 versus 718 events; Fig. 5B), suggesting that NKTR preferentially promotes exon inclusion. To validate these findings, we examined representative SE events in eight genes, including *AMBN*, *PPFIBP1*, *NAP1L4*, *PCBP2*, *PTS*, *RPP30*, *UBN2*, and *TRIM5*. Sashimi plots illustrated increased exon skipping in *AMBN* and *PPFIBP1* following *NKTR* loss, and RT-PCR analysis confirmed significant splicing alterations in all eight genes in D30 *NKTR* KO hCOs (Fig. 5C–F).

**Figure 5.**
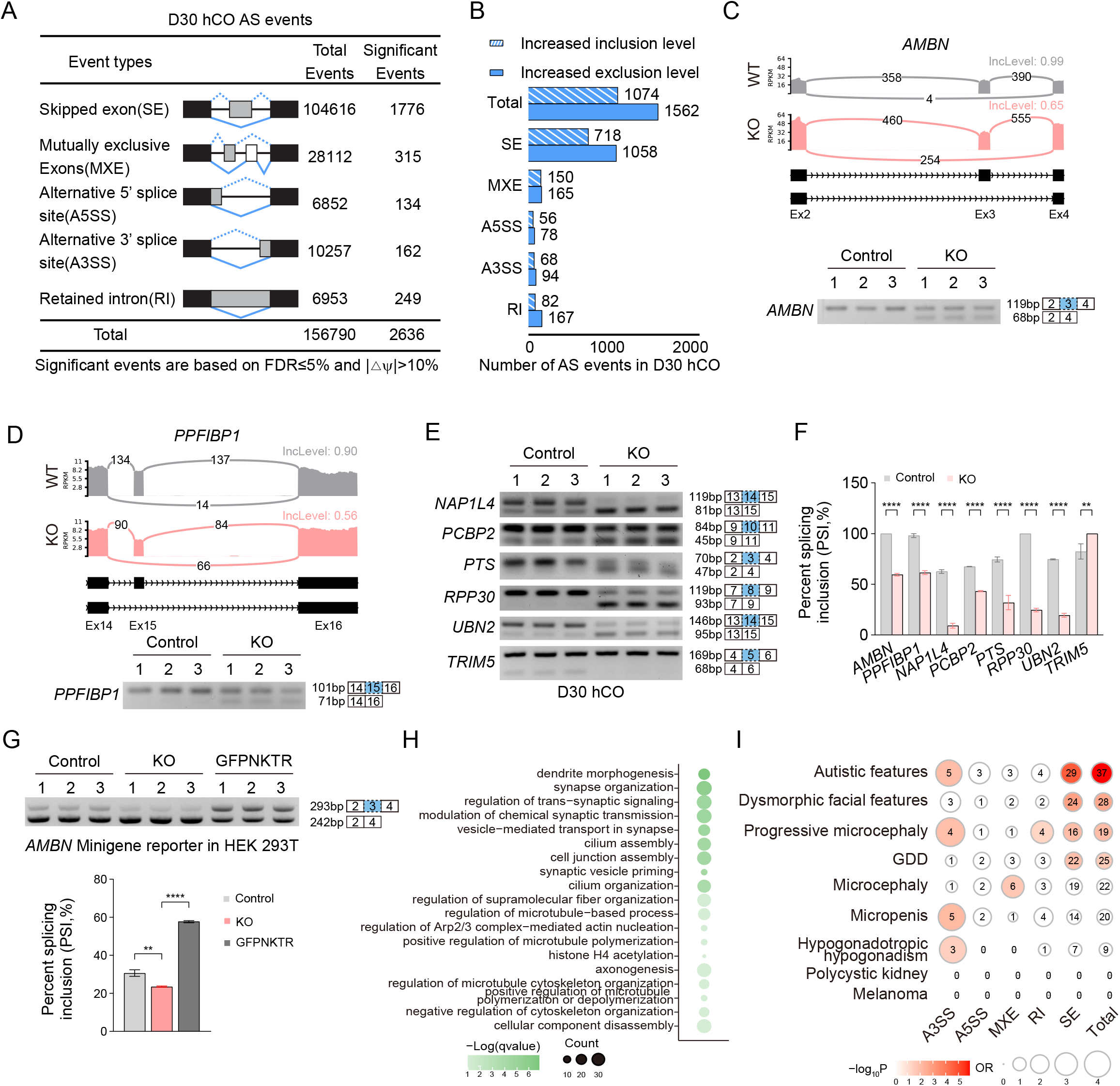
NKTR deficiency disrupts alternative pre-mRNA splicing of neurodevelopment-related genes. **(A)** Summary of the five major alternative splicing (AS) event types detected by rMATS in day-30 human cortical organoids (hCOs), including skipped exon (SE), mutually exclusive exons (MXE), alternative 5′ splice site (A5SS), alternative 3′ splice site (A3SS), and retained intron (RI). Significant events were defined by a false discovery rate (FDR) ≤ 0.05 and an absolute change in percent splicing inclusion (PSI) (|ΔPSI|) > 10 % between groups. **(B)** Numbers of significant AS events showing increased inclusion or exclusion in *NKTR* KO hCOs relative to control hCOs, grouped by AS event type. **(C, D)** Sashimi plots of representative SE events in *AMBN* (C) and *PPFIBP1* (D) in control and *NKTR* KO D30 hCOs, with corresponding semiquantitative RT–PCR validation. Exon structures, splice-junction read counts, inclusion levels, and amplicon sizes are indicated. **(E, F)** Semiquantitative RT–PCR validation of additional SE events in D30 control and *NKTR* KO hCOs (E) and quantification of PSI for the eight representative events shown in (C–E) (F). Exon composition and amplicon sizes are indicated beside the gels in (E). **(G)** Functional analysis of *AMBN* exon 3 inclusion using a minigene reporter in control HEK293T cells, *NKTR* KO HEK293T cells, and *NKTR* KO cells re-expressing GFP-NKTR. Representative RT–PCR products, exon composition, and amplicon sizes are shown above the PSI quantification. NKTR re-expression increased mean exon inclusion beyond control levels. **(H)** Functional enrichment analysis of genes with significantly altered SE events in D30 hCOs. Dot size indicates gene count, and color indicates −log(q value). **(I)** Enrichment of genes with significant AS events in OMIM-derived disease-associated gene sets, stratified by AS event type. Circle size indicates odds ratio (OR), color indicates −log₁₀(*P* value), and numbers indicate the number of overlapping genes. GDD, global developmental delay.

To determine whether NKTR-dependent splicing alterations are recapitulated *in vivo* and exhibit a conserved pattern across species, we performed complementary AS analyses in *Nktr^−/−^* mouse brains at postnatal day 21 (P21) and eight weeks of age (P56). Among 76,368 and 81,971 detected AS events at these respective stages, 253 and 539 were significantly altered (Supplementary Fig. 5A). SE events represented the predominant category at both stages, accounting for 184 events at P21 and 381 at P56. Consistent with the findings in human cortical organoids, the overall distribution of altered AS events showed a bias toward decreased PSI, with 140 versus 113 events at P21 and 319 versus 220 at P56 showing decreased and increased PSI, respectively (Supplementary Fig. 5B,C). RT-PCR and PSI quantification further validated altered splicing in six representative genes, *Adhfe1*, *Mtch2*, *Ndrg2*, *Zfp930*, *Adcyap1r1*, and *Fbf1* (Supplementary Fig. 5D–G). These findings therefore support a conserved role for NKTR in regulating neuronal RNA splicing across human and mouse models.

Given the multisystem manifestations observed in individuals with biallelic *NKTR* variants, we further investigated whether NKTR-dependent splicing alterations could also be detected in a non-neural cellular model. Transcriptome-wide AS analysis in NKTR-deficient HEK293T cells identified 1,696 significantly altered events among 155,368 detected AS events, including 1,090 SE events (Supplementary Fig. 5H). Among the significantly altered SE events, increased exon skipping was more frequent than increased exon inclusion (662 versus 428; Supplementary Fig. 5I). RT-PCR further confirmed altered splicing of the eight representative genes examined in hCOs (Supplementary Fig. 5J,K).

To further assess the role of NKTR in exon inclusion, we performed an *AMBN* minigene reporter assay in *NKTR* KO HEK293T cells. NKTR knockout significantly reduced the inclusion of exon 3 compared with control cells. Notably, re-expression of GFP-NKTR not only restored exon inclusion but increased it beyond control levels (Fig. 5G), suggesting that exon inclusion is sensitive to NKTR abundance and may be regulated in a dosage-dependent manner.

We next investigated the functional implications of NKTR-dependent splicing alterations. In human cortical organoids, genes exhibiting altered splicing were enriched in biological processes related to dendrite morphogenesis, synapse organization, trans-synaptic signaling, chemical synaptic transmission, and synaptic vesicle transport. Additional enriched processes included cilium organization, microtubule regulation, and cytoskeletal organization (Fig. 5H). Phenotype association analysis further linked these genes to several clinical features observed in individuals with biallelic *NKTR* variants, including autistic features, facial dysmorphism, progressive microcephaly, global developmental delay, and micropenis (Fig. 5I). Consistently, genes with altered splicing in *Nktr* knockout mouse brains were enriched in neuronal and synaptic pathways, including neuron-to-neuron synapses, postsynaptic density, asymmetric synapses, and postsynaptic specialization (Supplementary Fig. 5L). These findings demonstrate that NKTR deficiency causes widespread alternative splicing abnormalities across human cortical organoids, human cells, and mouse brain. The affected genes are enriched in pathways essential for neurodevelopment, neuronal morphology, and synaptic function, providing a potential molecular link between disrupted RNA splicing and the neurological manifestations of NKTR-associated disease.

## Discussion

In this study, we identify biallelic *NKTR* variants as a cause of a syndromic neurodevelopmental disorder and uncover an unexpected role for NKTR in the regulation of alternative pre-mRNA splicing. Genetic findings from seven unrelated families, together with complementary mouse and human cortical organoid models, establish an essential role for NKTR in brain development. Contrary to its historical description as a putative cell-surface receptor, NKTR localizes predominantly to the nucleus and associates extensively with the RNA splicing machinery. Loss of NKTR disrupts alternative splicing across human and mouse models, with a preferential reduction in exon inclusion affecting genes involved in neuronal development and function. A companion study by Oleari et al., submitted concurrently to medRxiv, independently implicates NKTR in both human developmental disorders and the regulation of pre-mRNA splicing. Thus, our findings reveal a previously unrecognized function of NKTR and expand the spectrum of human developmental disorders caused by defects in pre-mRNA splicing regulation.

The clinical manifestations associated with biallelic *NKTR* variants is characterized by microcephaly, craniofacial dysmorphism, severe developmental impairment, and frequent epilepsy. Importantly, the phenotype extends beyond the nervous system, with recurrent palatal abnormalities and additional involvement of the musculoskeletal, dental, ophthalmological, lymphatic, and genitourinary systems, suggesting a broader role for NKTR in human development. The predominance of nonsense and frameshift variants predicted to result in loss of NKTR function, together with their segregation with disease and the reduced protein abundance associated with the p.G75S missense variant, supports a recessive loss-of-function mechanism. In light of our identification of NKTR as a splicing factor, NKTR-related disease can be considered part of a growing spectrum of neurodevelopmental disorders caused by dysfunction of splicing regulators and spliceosomal proteins, including those associated with *NOVA2*, *SRRM2*, *FRA10AC1*, *PPIL1*, and *PRP17* (Chai et al., 2021b; Cuinat et al., 2022; Mattioli et al., 2020; von Elsner et al., 2022). Collectively, these disorders highlight the importance of tightly regulated pre-mRNA splicing programs during human development.

Our mouse and human cortical organoid models provide complementary insights into the developmental functions of NKTR. Constitutive deletion of *Nktr* in mice resulted in postnatal growth retardation and reduced brain volume, although several extra-neurological manifestations observed in affected individuals were not evident in knockout mice. The comparable reductions in brain volume following constitutive and neural lineage-specific deletion of *Nktr* indicate that NKTR deficiency within neural lineages is sufficient to impair brain growth. The reduced cortical neuron number and abnormalities in dendritic morphology further suggest defects in neuronal production and maturation. Particularly pronounced developmental abnormalities were observed in human cortical organoids, characterized by impaired growth, reduced progenitor proliferation and diminished neuronal representation. Notably, single-cell transcriptomic analysis revealed a marked increase in the relative abundance of ID1/ID3-enriched progenitor-like cells, accompanied by reductions in radial glia-like progenitors, cycling progenitors and neuronal populations. These changes suggest that NKTR deficiency disrupts the balance between distinct neural progenitor states and impairs cortical neurogenesis, consistent with the established role of alternative splicing in coordinating neural progenitor maintenance and neuronal differentiation (Weyn-Vanhentenryck et al., 2018; Zhang et al., 2016).

An unexpected finding of this study is the predominant nuclear localization of NKTR, which contrasts with its historical description as a putative cell-surface receptor involved in natural killer cell-mediated tumor recognition (Alkhatib et al., 1997; Anderson et al., 1993; Chambers et al., 1994). The nuclear localization of NKTR, together with its spatial overlap with nuclear speckles and Cajal bodies, places NKTR within nuclear compartments associated with pre-mRNA processing or spliceosome biogenesis. This localization is further supported by its extensive association with multiple spliceosomal complexes and trans-acting splicing factors identified by IP-MS and validated by co-immunoprecipitation and immunofluorescence. Notably, NKTR showed preferential association with several spliceosomal components, including PRPF8, SNRNP200, and EFTUD2, which participate in core spliceosomal rearrangements and catalytic steps. NKTR also associated with canonical SR splicing factors and SR-related proteins, including SRSF1, SRSF6, and SRRM2. The persistence or enhancement of several associations following RNase treatment suggests that these interactions are largely independent of RNA-mediated bridging. Nevertheless, these experiments do not establish direct binary interactions or define the precise stage of spliceosome function at which NKTR acts. Further studies will be needed to determine whether NKTR contributes to spliceosome assembly, rearrangement, or substrate recognition.

Consistent with its subnuclear localization to nuclear speckles and Cajal bodies and its extensive association with the splicing machinery, NKTR deficiency caused widespread alternative splicing abnormalities in human cortical organoids, HEK293T cells, and mouse brains. Our transcriptomic analyses provide functional evidence that NKTR is required for normal alternative pre-mRNA splicing. Widespread splicing alterations were detected in human cortical organoids, NKTR-deficient HEK293T cells, and *Nktr*-deficient mouse brains at two developmental stages. Across these models, skipped exons constituted the predominant class of altered splicing events, indicating a consistent involvement of exon recognition in NKTR-dependent splicing regulation. The recurrence of this pattern across human and mouse models supports a conserved contribution of NKTR to alternative splicing regulation. RT-PCR validation of representative transcripts, together with functional analysis using an *AMBN* minigene reporter, further strengthens this conclusion. Notably, NKTR re-expression increased *AMBN* exon inclusion beyond control levels, suggesting that exon recognition may be sensitive to NKTR abundance. Although this observation raises the possibility of dosage-dependent splicing regulation, further experiments using additional target transcripts and controlled NKTR expression levels will be required to establish the generality of this effect.

Importantly, genes with altered splicing were enriched in biological processes relevant to neuronal development and function, including dendrite morphogenesis, synapse organization, trans-synaptic signaling, and synaptic transmission. Similar enrichment of neuronal and synaptic pathways was observed in *Nktr*-deficient mouse brains, supporting the physiological relevance of NKTR-dependent splicing regulation. Phenotype association analysis further linked splicing-altered genes to several clinical features of affected individuals, including progressive microcephaly, developmental delay, autistic features, and dysmorphic abnormalities. Although these associations do not establish direct causal relationships between individual splicing events and specific clinical manifestations, they suggest that disruption of coordinated splicing programs affecting multiple neurodevelopmental genes may contribute to the complex disease phenotype.

Mice carrying the catalytically inactivating p.R66A substitution showed no significant reduction in body weight or brain volume, suggesting that NKTR supports somatic and brain growth independently of its PPIase activity. This observation parallels our previous finding for PPIL1 (Chai et al., 2021b) and highlights the importance of non-catalytic functions of cyclophilin-family proteins in development. Given its extensive associations with spliceosomal proteins, NKTR may function through non-catalytic interactions with the splicing machinery.

Several limitations of this study should be considered. Additional affected individuals and longitudinal clinical assessments will help better define the phenotypic spectrum and natural history of NKTR-associated disease. Although our findings establish a role for NKTR in alternative splicing regulation, the precise molecular mechanism by which NKTR promotes exon inclusion remains unclear. Moreover, the extent to which individual splicing abnormalities contribute to impaired neural development and other multisystem manifestations has yet to be determined. Functional studies of selected splicing events and targeted correction of aberrant splicing will be important for establishing these causal relationships.

In summary, our findings identify NKTR as a previously unrecognized nuclear splicing factor and establish biallelic *NKTR* variants as a cause of a syndromic neurodevelopmental disorder. By linking NKTR deficiency to widespread disruption of alternative pre-mRNA splicing and impaired brain development, this study expands our understanding of the molecular basis of RNA splicing-associated developmental disorders.

## Materials and methods

### Human subjects

Affected individuals were evaluated by local specialists at the participating centers. Clinical information was obtained from collaborating clinicians using a shared data collection form. All work with patients was approved by the UCSD IRB S99075 protocol 140028, the Royal Children’s hospital IRB HREC/16/RCHM/150 or local protocols, and performed according to accepted guidelines. Informed consent was obtained from all patients and/or their parents/guardians. All mutations were confirmed through Sanger sequencing based on familial genetic variation and inheritance.

### Genomic sequencing and variant analysis

All affected individuals underwent clinical evaluation and detailed pedigree assessment to determine the likely mode of inheritance. Genomic DNA extracted from peripheral blood samples of affected individuals and available family members was subjected to whole-exome or whole-genome sequencing. Variant calling, annotation, and filtering were performed according to previously established protocols (Chai et al., 2021a; Chai et al., 2021b; Novarino et al., 2014). Candidate variants were prioritized based on consistency with autosomal recessive inheritance, population allele frequencies in public databases, including gnomAD, evolutionary conservation, and predicted effects on protein function. Following the identification of biallelic NKTR variants in the initial cohort, additional unrelated families carrying biallelic NKTR variants were recruited through GeneMatcher (Sobreira et al., 2015). All reported NKTR variants were confirmed by Sanger sequencing, and segregation was assessed in available family members.

### Animal experiments

All animal procedures were conducted in accordance with the guidelines for the use of experimental animals and approved by the Ethics Committee of Capital Medical University (approval no. AEEI-2021-295). All mice were of the C57BL/6 background and were housed under standard laboratory conditions with a 12-hour light/dark cycle, with ad libitum access to food and water. The mice used in this study included wild-type C57BL/6J mice (Charles River), *Dppa3-IRES-Cre* mice (Shanghai Model Organisms Center, Inc., #NM-KI-00040), *Nestin-Cre* mice (The Jackson Laboratory, #003771), *Nktr-flox* mice (GemPharmatech, #T008005), and *Nktr*^p.R66A^ knock-in mice (Cyagen).

To generate *Nktr^p.R66A^* knock-in mice, gRNA targeting the sequence 5′-TAAAGTTTTTAACCACACGG-3′, the single-strand repair DNA containing p.R66A (CGT to GCA), and Cas9 protein were co-injected into fertilized mouse oocytes. Mice with the correct genotype were backcrossed with C57BL/6J WT mice for at least two generations, then bred to produce homozygous mice for phenotypic analysis.

To generate conditional *Nktr* knockout (cKO) mice, homozygous *Nktr-flox* mice were first crossed with *Nestin-Cre* mice to obtain *Nestin-Cre; Nktr^fl/+^* mice. *Nestin-Cre; Nktr^fl/+^* mice were subsequently crossed with homozygous *Nktr-flox* mice to generate cKO (*Nestin-Cre; Nktr^fl/fl^*). cKO and their Cre-negative *Nktr^fl/fl^* littermates were used for experiments.

To generate *Nktr* knockout mice, homozygous *Nktr-flox* mice were first crossed with *Dppa3-IRES-Cre* mice to induce germline deletion of *Nktr*. The resulting Cre-positive mice were subsequently crossed with wild-type mice to obtain Cre-negative *Nktr^+/−^* mice, which were then intercrossed to generate *Nktr^−/−^* mice. Unless otherwise specified, animals were compared with same-sex littermates. All animal experiments were conducted and reported according to the ARRIVE guidelines.

### Mouse brain MRI

Mice were anesthetized with isoflurane (2% for induction and 1.5–2.0% for maintenance), with respiration and body temperature monitored throughout imaging. Brain MRI was performed using a PharmaScan 70/16 US system (Bruker). T2-weighted images were acquired using a TurboRARE sequence with the following parameters: TR/TE = 4263/35 ms, slice thickness = 0.4 mm, field of view = 20 × 20 mm, matrix size = 256 × 256, and three averages.

### Behavioral tests

All behavioral tests were performed using sex-matched littermates by investigators blinded to the genotypes. Open field: Mice were placed in the center of an open field apparatus (40 × 40 × 50 cm) and allowed to freely explore for 5 min. Total distance traveled and time spent in the central area (20 × 20 cm) were analyzed using SMART 3.0 software. Contextual fear conditioning: Mice were allowed to explore a fear conditioning chamber for 2 min, followed by a 30 s auditory stimulus (80 dB, 2.5 kHz) paired with a foot shock (0.7 mA) during the final 2 s. After 20 h, mice were re-exposed to the same chamber, and freezing time was quantified using Xeye software (Zslab). Y-maze test: Mice were allowed to explore two accessible arms of a Y-maze for 10 min, with the third arm blocked. After a 4 h interval, mice were allowed to explore all three arms for 5 min. Time spent in the novel arm and latency to enter the novel arm were analyzed using Smart 3.0 software (Panlab). Three-chamber test: Social behavior was assessed in 3-month-old mice using a three-chamber apparatus (60 × 40 × 22 cm). The test consisted of three 10 min phases: habituation (two objects), sociability (an unfamiliar wild-type mouse versus an object), and social novelty (a familiar mouse versus a novel mouse). The time spent exploring each compartment was recorded. Grid test: Muscle strength was assessed using a metal grid (43 cm in length, 12 mm mesh openings) positioned 40 cm above the table. Mice were placed at the center of the grid, which was then inverted. The latency to fall was recorded, with a cutoff time of 60 s.

### Cell culture

HEK293T cells were maintained in high-glucose Dulbecco’s modified Eagle medium supplemented with 10% fetal bovine serum (FBS) and 1% penicillin–streptomycin (DMEM; Procell, #PM150210B). *NKTR* knockout (KO) cells were generated using CRISPR/Cas9 with a guide RNA designed using CHOPCHOP (TAAAGTTTTTAACCACACGA). Single-cell clones were isolated by limiting dilution and validated by PCR and Sanger sequencing. To stably express GFP-NKTR in *NKTR* KO cells, PiggyBac transposon and transposase plasmids were co-transfected at a 5:2 ratio. After 72 h post-transfection, cells were selected with 2 μg/mL puromycin for one week. GFP-positive clones were isolated, and GFP-NKTR expression was confirmed by western blotting.

Human induced pluripotent stem cells (hiPSC-B1, Cellapybio) were maintained under feeder-free conditions in StemFlex medium (Thermo Fisher Scientific, #A3349401). *NKTR* KO hiPSCs were generated by electroporation of CRISPR/Cas9 ribonucleoprotein complexes containing an sgRNA (AGAGCATATAGACCACCTAG) using the Lonza CM-115 program. Cells were subsequently cultured on Matrigel-coated plates in the presence of a ROCK inhibitor. Individual clones were isolated and validated by PCR and Sanger sequencing. All hiPSC lines were assessed for pluripotency and chromosomal integrity. All cell lines tested negative for mycoplasma contamination.

### Generation of human cortical organoids

Human cortical organoids (hCOs) were generated from hiPSCs as previously described (Revah et al., 2022). Briefly, hiPSCs were dissociated with Accutase (STEMCELL Technologies, #07920) at 37°C for 7 min and seeded at 3 × 10⁶ cells per well in AggreWell 800 plates containing StemFlex medium (Thermo Fisher Scientific, #A3349401) supplemented with 10 μM Y-27632 (STEMCELL Technologies, #72304). After 24 h, cell aggregates were transferred to ultra-low-attachment dishes containing Essential 6 medium (Thermo Fisher Scientific, #A1516401) supplemented with 2.5 μM dorsomorphin (Sigma-Aldrich, #P5499) and 10 μM SB-431542 (Tocris, #1614). The medium was replaced daily until day 6. From day 6 to day 24, neurospheres were maintained in neural culture medium consisting of Neurobasal-A, B-27 without vitamin A, GlutaMAX, and penicillin–streptomycin (Thermo Fisher Scientific, #10888022, #12587010, #35050061, and #15140122, respectively), supplemented with 20 ng/mL EGF (R&D Systems, #259-HE-050/CF) and 20 ng/mL FGF2 (MedChemExpress, #HY-P7331). From day 25 to day 42, the medium was supplemented with 20 ng/mL BDNF (PeproTech, #450-02) and 20 ng/mL NT-3 (PeproTech, #00283320) and replaced every other day. From day 43 onward, hCOs were maintained in neural culture medium without additional growth factors, with medium changes every 4–6 days.

### Western blotting

HEK293T cells were lysed using RIPA (Solarbio, #R0010) lysis buffer supplemented with a protease inhibitor (Roche, #4693132001). Total protein was quantified using the Pierce BCA Protein Assay Kit (Thermo Fisher Scientific, #23227). Cell lysates were separated by SDS-PAGE (GenScript, #M00654) and transferred onto a PVDF membrane (Millipore, #IPVH00010). After transfer, the membrane was washed in TBST buffer (Solarbio, #T1085) for 10 minutes, then blocked with 5% skim milk in TBST at room temperature for 1 hour. The blocked membrane was incubated overnight at 4°C with anti-PRPF19 antibody (1:250, Santa Cruz Biotechnology, #sc-514338), anti-EFTUD2 antibody (1:1000, Proteintech, #10208-1-AP), anti-TXNL4A antibody (1:500, Santa Cruz Biotechnology, #sc-514093), anti-CDC5L antibody (1:500, Santa Cruz Biotechnology, #sc-398280), anti-CD2BP2 antibody (1:1000, ABclonal Technology, #A19891), anti-SNRNP200 antibody (1:500, Santa Cruz Biotechnology, #sc-393170), anti-PRPF6 antibody (1:500, Santa Cruz Biotechnology, #sc-166889), anti-PRPF8 antibody (1:250, Santa Cruz Biotechnology, #sc-55533), anti-SNRPA antibody (1:500, Santa Cruz Biotechnology, #sc-376027), anti-SNRPA1 antibody (1:1000, Santa Cruz Biotechnology, #sc-393804), anti-PRPF31 antibody (1:1000, Santa Cruz Biotechnology, #sc-166792) diluted in 5% BSA/TBST buffer. The membrane was washed three times with TBST and incubated at room temperature for 1 hour with HRP-conjugated anti-rabbit or anti-mouse secondary antibodies (1:5000, ZSGB-BIO, #ZB-2301, #ZB-2305). The membrane was exposed to ECL substrate (Millipore, #WBKLS0500) and signals were captured using a ChemiDoc system (Bio-Rad).

### Immunofluorescence staining

Tissues or cells were fixed with 4% PFA, and tissues were cryoprotected in 30% sucrose. Cryosections with a thickness of 14 μm were prepared for immunostaining. The following primary antibodies were used for staining: Mouse anti-MBP (Abcam, #ab7349), Mouse anti-NeuN (Abcam, #ab104224), Mouse anti-CTIP2 (Abcam, #ab18465), Goat anti-SOX2 (Bio-techne, #AF2018), Rabbit anti-Phospho-Histone H3 (Ser10) (Cell Signaling Technology, #9701s), Rabbit anti-Ki67 (Abcam, #ab15580), Mouse anti-ATRX (Santa Cruz Biotechnology, #sc-55584), Mouse anti-Coilin (Abcam, #ab11822), Mouse anti-PML (Santa Cruz Biotechnology, #sc-966), Mouse anti-SC35 (Abcam, #ab11826), Rabbit anti-NCL (Proteintech, #10556-1-AP), Rabbit anti-NKTR (1:400, Invitrogen, #PA5-67992), Mouse anti-U1SNRNP70 (Santa Cruz Biotechnology, #sc-390899), Mouse anti-SNRPA1 (Santa Cruz Biotechnology, #sc-393804), Rabbit anti-EFTUD2 (Proteintech, #10208-1-AP), Mouse anti-PRPF19 (Santa Cruz Biotechnology, #sc-514338), Rabbit anti-PININ (Proteintech, #18266-1-AP), Mouse anti-NREBP (Santa Cruz Biotechnology, #sc-398508), Mouse anti-SMN (Santa Cruz Biotechnology, #sc-32313), Endogenous NKTR signals were amplified using a tyramide signal amplification (TSA) kit (Thermo Fisher Scientific) according to the manufacturer’s instructions. Images were captured using a Zeiss LSM 980 confocal microscope and Mica Microsystems imaging system. Image analysis was performed using Fiji and QuPath software.

### Sparse labeling of neurons for analysis of dendrites and spines

To sparsely label mouse cortical neurons and pyramidal neurons in the hippocampal CA1 region, we used two viral vectors: rAAV-EF1a-DIO-EGFP-WPRE-hGH polyA and rAAV-hSyn-Cre-WPRE-hGH polyA. Stereotaxic injections of these viruses were performed, and tissue was collected two weeks after viral injection. For the analysis of dendrites and spines, 150 μm thick tissue slices were prepared. Dendritic images were obtained using a Zeiss LSM 980 confocal microscope, and the second segment of the apical dendrite spine was imaged using a 63x oil immersion objective. Dendritic morphology was analyzed with Imaris software, while spine types were classified and analyzed using ImageJ.

### RNA sequencing and data analysis

Total RNA was extracted using the RNeasy Plus Mini Kit (QIAGEN) according to the manufacturer’s instructions. RNA samples with an RNA integrity number (RIN) > 7 and a total amount > 1 μg were used for library preparation. Following oligo(dT)-mediated mRNA enrichment, cDNA libraries were constructed, quantified using Qubit, and sequenced on an Illumina NovaSeq 6000 platform with 150 bp paired-end reads, yielding 15 Gb of sequencing data per sample. Raw reads were processed using fastp for adapter removal and quality filtering. Ribosomal RNA reads were removed by alignment to the SILVA database. Clean reads were aligned to the human (GRCh38/hg38) or mouse (GRCm39) reference genome using STAR in end-to-end mode (Dobin et al., 2013). Alternative splicing events were identified using rMATS v3.2.5 (Shen et al., 2014). Differential gene expression was analyzed using DESeq2 (Love et al., 2014). GO and KEGG enrichment analyses were performed using Metascape (Zhou et al., 2019). Sashimi plots were generated using rmats2sashimiplot.

### Single-cell RNA sequencing

Freshly prepared single-cell suspensions were adjusted to a concentration of 700-1200 cells/μL. The library construction and sequencing were performed according to the protocol of the 10× Genomics Chromium Next GEM Single Cell 3’ Reagent Kits v3.1 (10× Genomics, #1000268). The constructed libraries were sequenced on the Illumina NovaSeq 6000 PE150 platform for high-throughput sequencing. Sequencing was provided by OE Biotech Co., Ltd. (Shanghai, China).

### Single-cell RNA sequencing data processing and quality control

Raw single-cell RNA-seq reads were aligned to GRCh38 (10x Genomics; refdata-gex-GRCh38-2020-A) and quantified using Cell Ranger (v8.0.1). Filtered feature-barcode matrices were processed in Seurat (v5.1.0) (Hao et al., 2024). Quality control retained cells with 400 < nFeature_RNA ≤ 6,000, 1,000 < nCount_RNA ≤ 40,000, and mitochondrial gene expression < 10%; lower-bound filters were applied per sample and upper-bound filters after merging. Counts were log-normalized (scale factor = 1e6), cell-cycle scores were calculated, and expression was scaled with cell-cycle regression. Highly variable genes were selected using the *vst* method (top 2,500) and used for PCA, UMAP, neighbor graph construction, and clustering. Potential doublets were identified and removed using scDblFinder (v1.16.0) (Germain et al., 2021).

### Data integration, clustering, and dimensionality reduction

Following quality control, gene expression data were normalized and scaled in Seurat. Principal component analysis was performed using the 2,500 most variable genes, and Harmony (v1.2.3) was used to correct for sample-level batch effects (Korsunsky et al., 2019). Graph-based clustering on the first 30 Harmony dimensions at a resolution of 0.3 identified 14 clusters (c1–c14). For visualization, UMAP coordinates were computed on the Harmony embedding.

### Visualization of cell clusters, marker genes, and relative proportions

The UMAP embedding was displayed separately for control and *NKTR* KO organoids. Dot plots display scaled mean expression of selected marker genes representing progenitor (*SOX2*, *PAX6*, *ID3*, *ID1*, *OTX2*, and *CA2*), neuronal (*STMN2*, *GRIA2*, *SNAP25*, *TBR1*, *NEUROD2*, and *MAPT*), and proliferating markers (*TOP2A* and *MKI67*). Relative cluster abundances in the two groups were visualized as stacked proportion bar plots.

### Immunoprecipitation

HEK293T cells were seeded in 10 cm culture dishes and transfected with plasmids using Lipofectamine 2000. Forty-eight hours post-transfection, cells were lysed in a lysis buffer containing a protease inhibitor cocktail (Roche Applied Science, 11836170001) with the following composition: 137 mM NaCl, 1% Triton X-100, 20 mM Tris-HCl (pH 8.0), 10% glycerol, and 2 mM EDTA. The cell lysates were centrifuged at 16,000 g for 15 minutes at 4°C, and the supernatant was collected as the input fraction. The remaining supernatant was incubated overnight at 4°C with Dynabeads G (40 μL Dynabeads G + 10 μg antibody) that had been pre-coupled with the antibody. The beads were washed with PBST (PBS, pH 7.4, 0.1% Tween 20), and then boiled in 2X SDS sample buffer (62.5 mM Tris-HCl, pH 6.8; 2% SDS; 10% (v/v) glycerol; 0.002% bromophenol blue) for 10 minutes to elute the proteins. β-mercaptoethanol was added at a 1/20 ratio. The samples were then analyzed by mass spectrometry or western blotting.

### LC-MS/MS and data analysis

The mass spectrometry experiment was completed by PTM-Biolab. Protein samples were subjected to in-gel digestion following reduction with 10 mM dithiothreitol for 1 h at 37°C and alkylation with 55 mM iodoacetamide for 45 min in the dark. Proteins were digested with trypsin at an enzyme-to-protein ratio of 1:50 for 20 h at 37°C. Peptides were separated using an EASY-nLC 1000 system and analyzed on a Q Exactive Plus mass spectrometer (Thermo Fisher Scientific). Chromatographic separation was performed at 400 nL/min using a 30 min acetonitrile gradient. MS and MS/MS spectra were acquired at resolutions of 70,000 and 17,500, respectively, in data-dependent acquisition mode. MS/MS data were analyzed using Proteome Discoverer v2.4 against the human Swiss-Prot database. The precursor and fragment ion mass tolerances were set to 10 ppm and 0.02 Da, respectively. Only high-confidence peptides with scores greater than 20 were retained. Proteins were ranked by the number of unique peptides identified. GO and KEGG enrichment analyses were performed using Metascape, and heatmaps were generated in R.

### RNA fluorescence in situ hybridization

RNA fluorescence in situ hybridization (RNA FISH) was performed as previously described (Klimesova et al., 2021), with minor modifications. Briefly, cells were fixed in 4% paraformaldehyde for 10 min, incubated in 0.1 M glycine/0.2 M Tris-HCl (pH 7.4) for 10 min, and then incubated in 50% formamide/2× SSC for 10 min. Hybridization was performed at 37°C for 1 h with 2 μM DNA probe in hybridization buffer containing 50% formamide/10% dextran sulfate/1% BSA/2× SSC. Cells were subsequently washed in 50% formamide/2× SSC at 37°C for 20 min, followed by 2× SSC at 37°C for 20 min and 1× SSC at room temperature for 20 min. Slides were rinsed in PBS and mounted using a DAPI-containing mounting medium, and images were acquired using a Zeiss LSM 980 confocal microscope.

### Semiquantitative RT-PCR

RNA extraction was performed using the QIAGEN RNeasy Plus Mini Kit according to the manufacturer’s instructions. Total RNA (1 μg) was reverse transcribed using the HiScript IV 1st Strand cDNA Synthesis Kit (Vazyme, #R412-02), with Minus Reverse Transcription (RT) as the negative control to ensure complete removal of gDNA.

### Data Availability

Data supporting the findings of this study are available from the corresponding authors upon reasonable request. Access to individual-level clinical and genetic data is subject to applicable ethical approvals and participant confidentiality requirements.

### Statistical analysis

Unless otherwise indicated, data points represent biological replicates, and quantitative data are presented as mean ± SEM. Statistical analysis was performed using GraphPad Prism. For normally distributed data, comparisons between two groups were performed using two-tailed unpaired Student’s t-tests. One-way or two-way analysis of variance (ANOVA) was used where appropriate. Statistical significance was defined as *P* < 0.05 and is indicated in the figures as follows: ns, not significant; * *P* < 0.05; ** *P* < 0.01; *** *P* < 0.001; and **** *P* < 0.0001.

## Data Availability

All data produced in the present study are available upon reasonable request to the authors

## Use of Generative AI

ChatGPT (OpenAI) was used to assist with language editing and improve the clarity and readability of the manuscript. All AI-assisted revisions were reviewed and approved by the authors, who take full responsibility for the accuracy, originality, and integrity of the manuscript.

## Acknowledgements

We thank Jianying Duo and Yue Huang for their help with tissue sectioning, and Dr. Mingyang Wang for administrative support. We thank the Biological Library Core and the Equipment Core at the Chinese Institutes for Medical Research (CIMR), Beijing, for providing plasmids and access to an ultracentrifuge, respectively. We also thank the Medical Imaging Core Facility of the Central Laboratory at Capital Medical University for assistance with MRI acquisition.

## Author Contributions

Project conceptualization: G.C., J.H.; Experimental performance: X.W., X.Z., R.Z., Z.L., J.L., Y.L., J.C.; Data analysis: X.W., X.Z., R.Z., Y.H., S.L., Y.L., J.C., D.L., F.W., G.C.; Clinical recruitment and characterization: N.B., L.G., L.P., I.B., J.A.M., R.G.F., A.Z., C.P., M.T., R.M., H.H., F.R., S.M., N.E., M.S., M.S.Z., J.G.G.; Writing – original draft: X.W., X.Z., G.C.; Writing – review & editing: X.W., X.Z., Y.D., J.H., G.C..

