## Supplementary Fig. for "NKTR Is a Novel Splicing Factor Underlying a Syndromic Neurodevelopmental Disorder"

### Supplementary Figure Legend

#### Supplementary Figure 1

(A) Sanger sequencing chromatograms showing segregation of *NKTR* variants in Families 1–3: c.1604C>A (p.Ser535*) in Family 1, c.1115T>G (p.Leu372*) in Family 2, and c.1211dup (p.Arg405Glufs*8) in Family 3. Both parents were heterozygous for the respective variant in each family. Genotypes are shown next to each chromatogram. Red boxes mark the substituted nucleotides in Families 1 and 2, and red arrows indicate the site of the duplication in Family 3. WT denotes the reference allele, and dup denotes the duplication allele. (B) Expression of *NKTR* (ENSG00000114857) in human tissues, from the Genotype-Tissue Expression (GTEx) project.

#### Supplementary Figure 2

(A) X-ray crystal structure of the human NKTR peptidyl-prolyl isomerase domain (PDB ID 2HE9), visualized in PyMOL. The putative catalytic pocket is highlighted in pink, and Arg66 (R66) is labeled. (B) Total hanging duration in the inverted grid test in WT and $Nktr^{-/-}$ mice. (C,D) Time spent in the novel arm (C) and latency to first enter the novel arm (D) during the Y-maze test. (E) Social preference index in the three-chamber sociability test. (F-H) Representative myelin basic protein (MBP) immunofluorescence (green) images (F) and quantification of MBP-positive area (G) and fluorescence intensity (H). Scale bar, 50 μm. (I,J) Sholl analysis of apical (I) and basal (J) dendritic arbors of hippocampal neurons from WT and $Nktr^{-/-}$ mice. (K) Quantification of stubby, mushroom, and long thin dendritic spine densities in hippocampal neurons, expressed per 10 μm of dendrite. (L) Representative coronal histological sections of the craniofacial region from WT and $Nktr^{-/-}$ mice. Scale bar, 800 μm. (N) Sperm counts in WT, $Nktr^{+/-}$, and $Nktr^{-/-}$ mice. (O,P) Schematic illustrating sperm velocity parameters (O) and their quantification (P): curvilinear velocity (VCL), average path velocity (VAP), and straight-line velocity (VSL). (M) Serum testosterone concentrations in WT, $Nktr^{+/-}$, and $Nktr^{-/-}$ mice.

#### Supplementary Figure 3

(A) Sanger sequencing confirming CRISPR-Cas9-mediated genome editing in two independent *NKTR* knockout (KO) iPSC lines derived from a healthy control. (B) Representative karyotype analysis of *NKTR* KO iPSCs. (C) Heatmap showing the expression of pluripotency-associated genes in control and *NKTR* KO-1 iPSCs and day-30 and day-60 human cortical organoids (hCOs). (D) Uniform manifold approximation and projection (UMAP) of single-cell RNA sequencing data from day-60 control and *NKTR* KO human cortical organoids (hCOs), with cells colored by cluster (c1–c14). (E) UMAP feature plot showing *NKTR* expression across cells in day-60 hCOs. Color indicates expression level. (F,G) Representative immunofluorescence images of day-60 (D60) control and NKTR KO-1 hCOs stained for phospho-histone H3 (PH3, red) and DAPI (blue) (F), with quantification of $PH3^+$ cells as a percentage of $DAPI^+$ nuclei (G). Scale bar, 50 μm. (H-J) Representative images of KI67 (red) and EdU (magenta) labeling in D60 control and *NKTR* KO-1 hCOs (H), with quantification of $KI67^+$ cells (I) and $EdU^+$ cells (J) as percentages of $DAPI^+$ nuclei. Scale bar, 50 μm.

#### Supplementary Figure 4

(A) Representative fluorescence images of *NKTR*-knockout HEK293T cells stably expressing GFP-tagged NKTR. Cells were stained with an anti-NKTR antibody (magenta), and nuclei were counterstained with DAPI (blue). (B) Heatmap showing the top 50 proteins identified by GFP immunoprecipitation followed by mass spectrometry (IP-MS) in cells stably expressing GFP-NKTR, ranked by the number of unique peptides. Results from the GFP IP and IgG control IP are shown side by side. (C) Network of enriched functional terms among NKTR-associated proteins identified by IP–MS. Each node represents an enriched term, and edges connect terms with overlapping gene sets. Node colors indicate functional clusters, labeled by their representative terms in the key. (D) RNA fluorescence in situ hybridization (RNA-FISH) showing co-localization of GFP-NKTR puncta (green) with U1, U2, U4, U5, and U6 snRNAs (red). Boxed regions are enlarged in the adjacent panels, with corresponding fluorescence intensity plot profiles shown on the right. Scale bar, 5 μm (overview) and 1 μm (magnified view).

#### Supplementary Figure 5

(A) Total and significantly altered alternative splicing (AS) events identified by rMATS in wild-type (WT) and $Nktr^{-/-}$ mice at postnatal day 21 (P21) and day 56 (P56). Event types include skipped exon (SE), mutually exclusive exons (MXE), alternative 5′ splice site (A5SS), alternative 3′ splice site (A3SS), and retained intron (RI). Significant events were defined by a false discovery rate (FDR) $\leq 0.05$ and an absolute change in percent spliced in ($|\Delta PSI|$) > 10%. (B, C) Numbers of significant AS events showing increased inclusion (hatched bars) or exclusion (solid bars) in $Nktr^{-/-}$ mice relative to WT controls at P21 (B) and P56 (C). (D, E) Sashimi plots showing read coverage and splice-junction read counts for representative SE events in *Ndrg2* (D) and *Fbf1* (E) in P56 WT and $Nktr^{-/-}$ mice, with corresponding semiquantitative RT-PCR validation below. (F) Semiquantitative RT-PCR validation of additional SE events in P56 WT and $Nktr^{-/-}$ mice. (G) Quantification of PSI for the events shown in (D–F). (H) Total and significantly altered AS events identified by rMATS in control and *NKTR* KO HEK293T cells. Significant events were defined by a false discovery rate (FDR) $\leq 0.05$ and an absolute change in percent spliced in ($|\Delta PSI|$) > 10%. (I) Numbers of significant AS events showing increased inclusion (hatched bars) or exclusion (solid bars) in *NKTR* KO HEK293T cells relative to controls. (J) Semiquantitative RT-PCR validation of representative SE events in control and *NKTR* KO HEK293T cells. Schematics indicate the exon composition and size of each RT-PCR product. (K) Quantification of PSI for the events shown in (J). (L) Functional enrichment analysis of genes with significantly altered SE events in mice at P21 and P56. Dot size indicates gene count, and color indicates $-\log_{10}$(*q* value).

### Supplementary Figure1

A

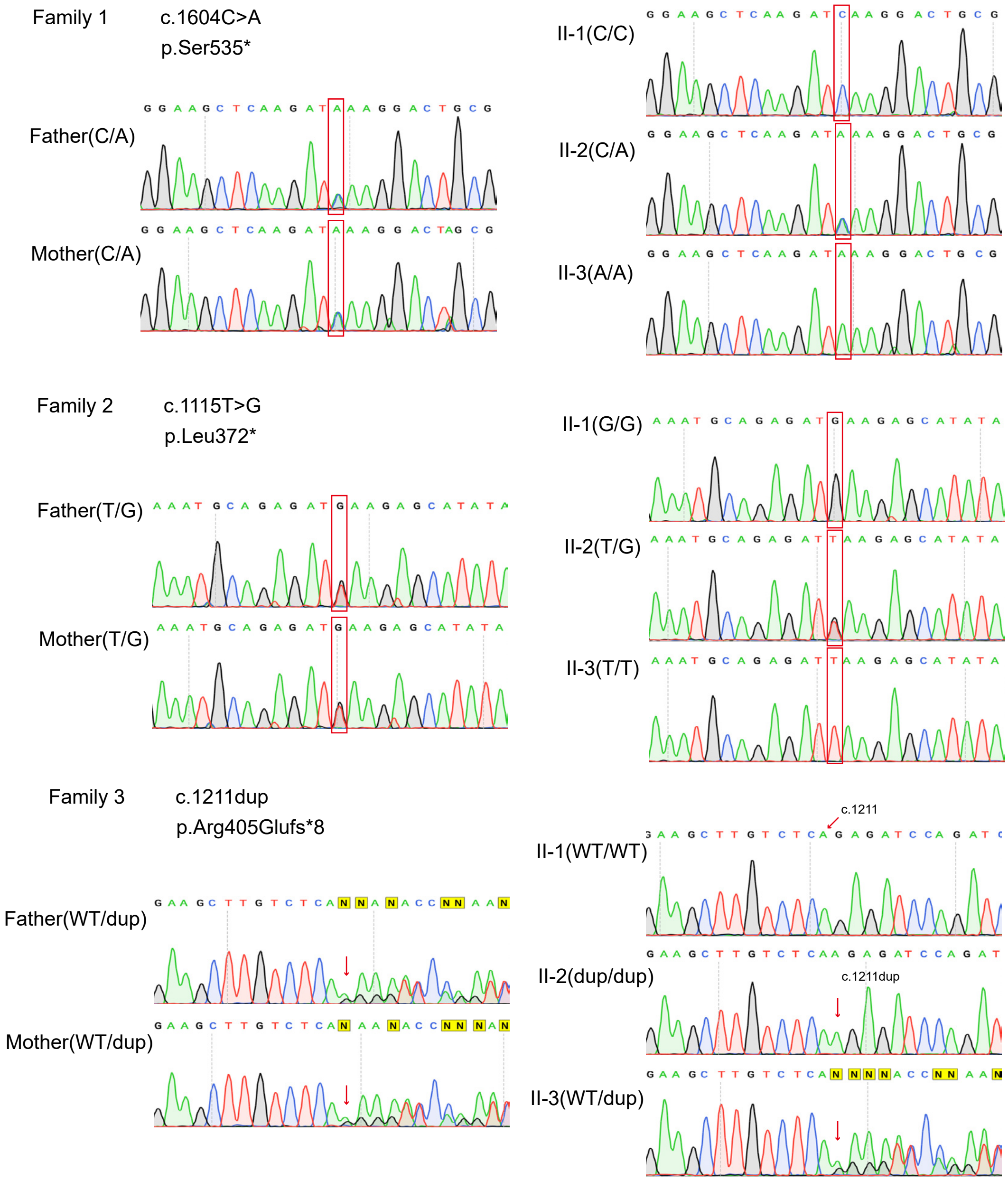


B

Bulk tissue gene expression for NKTR (ENSG00000114857.19)

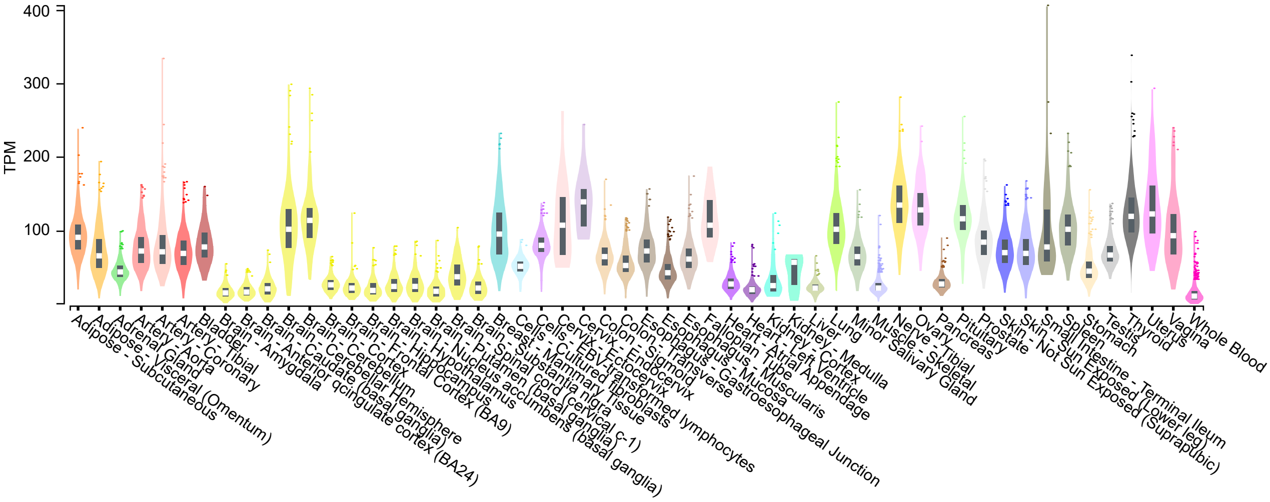

### Supplementary Figure2

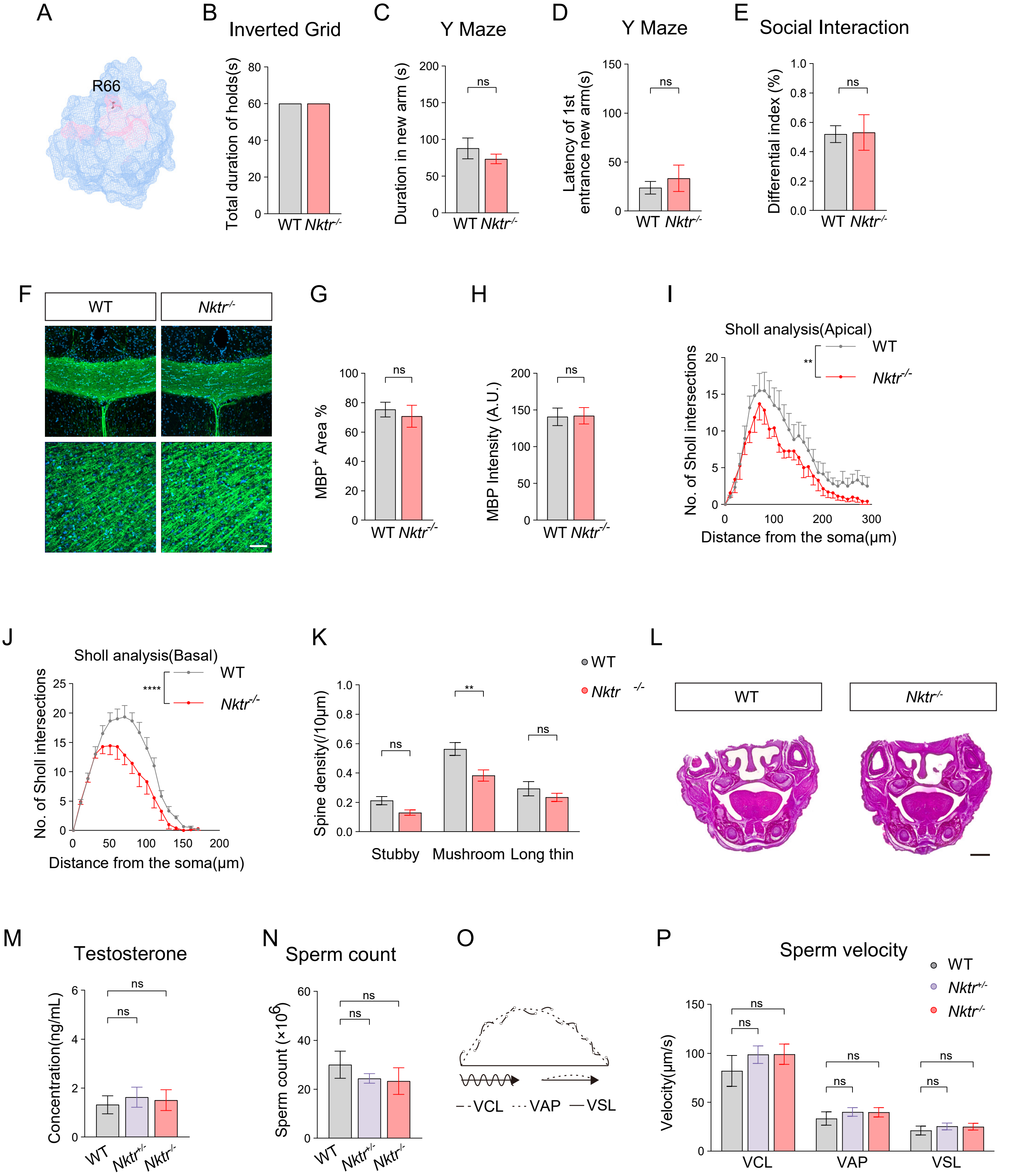

### Supplementary Figure3

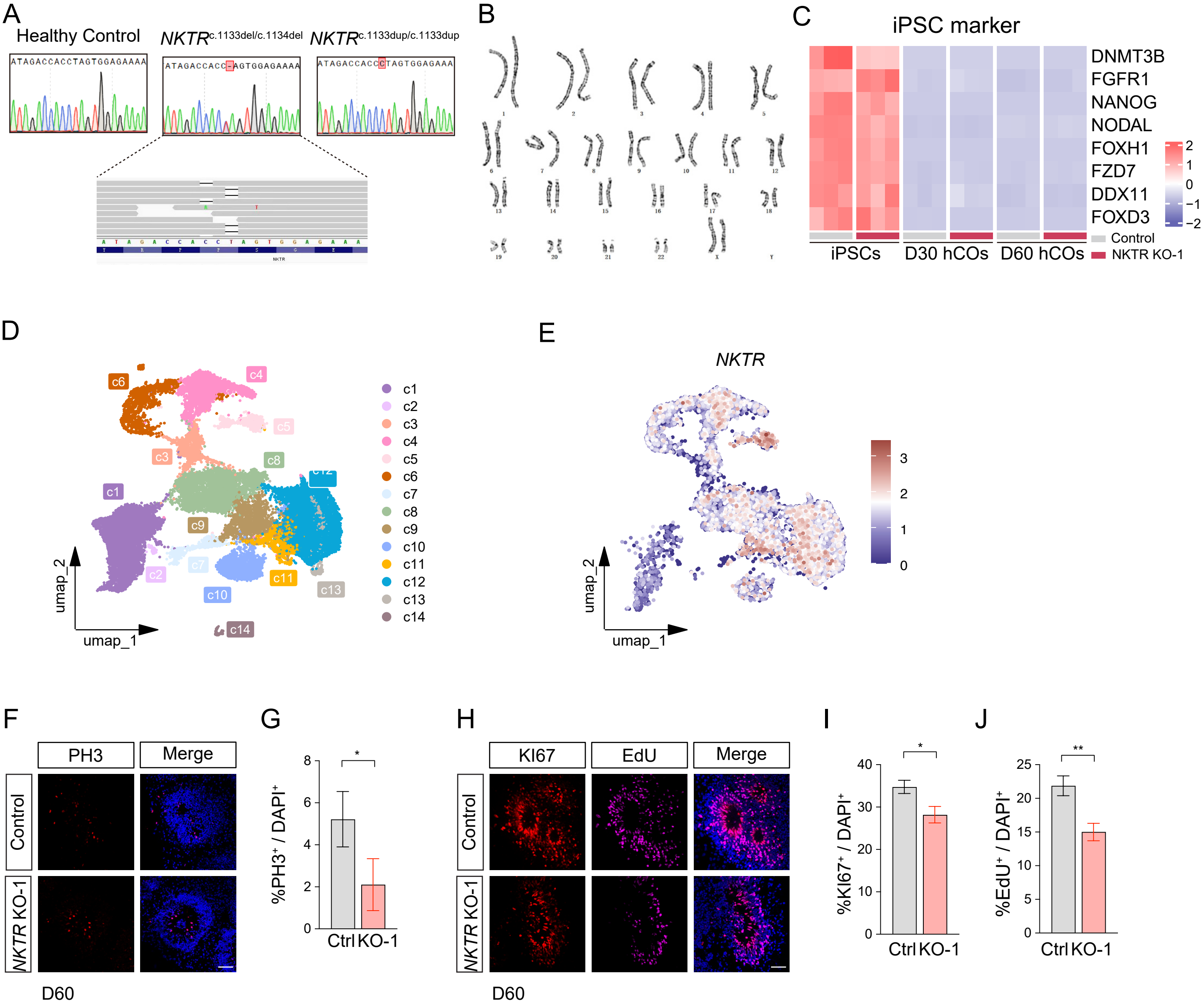

### Supplementary Figure4

A.

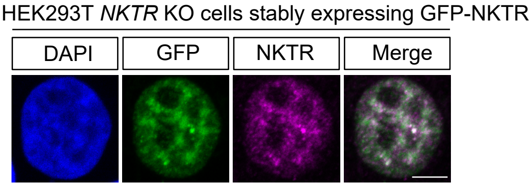


B.

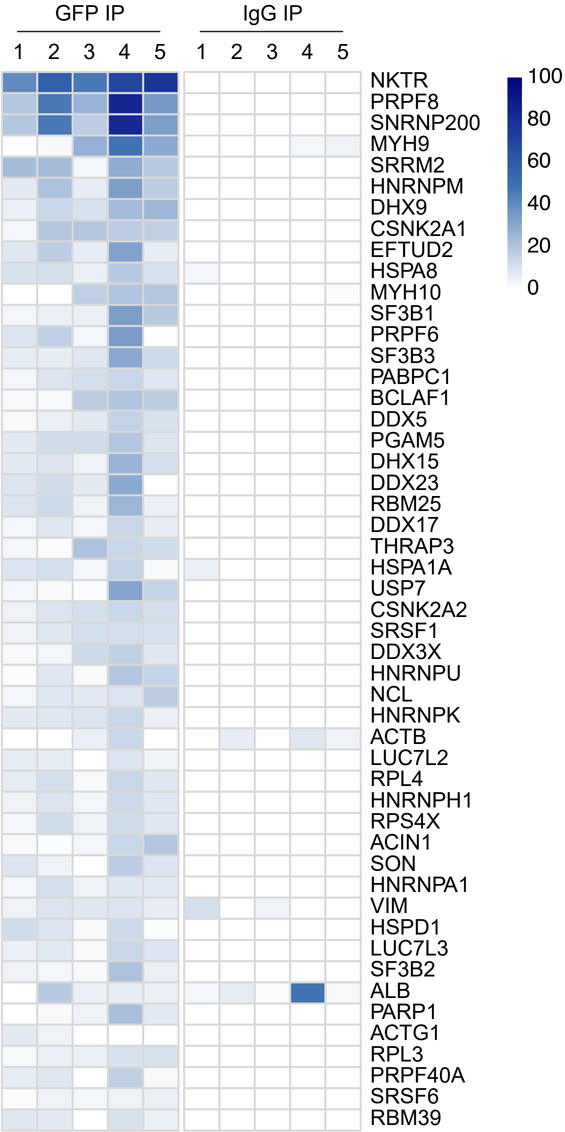


C.

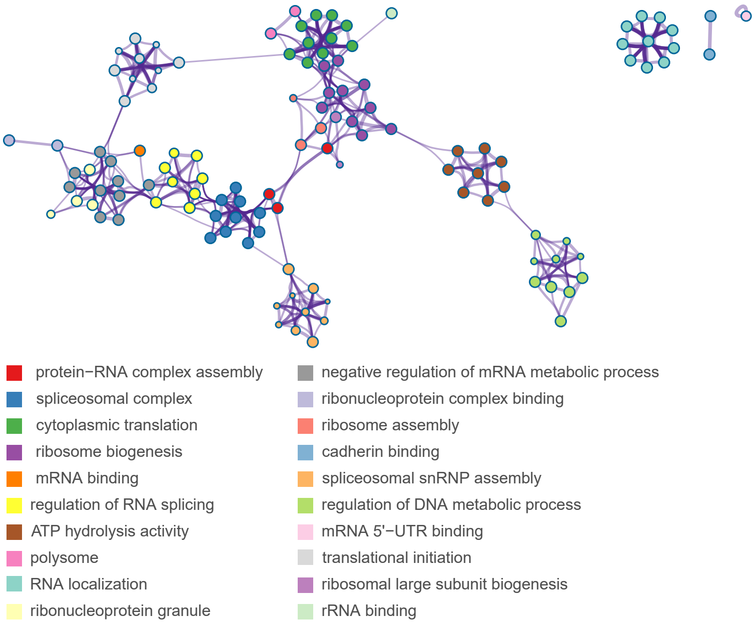


D.

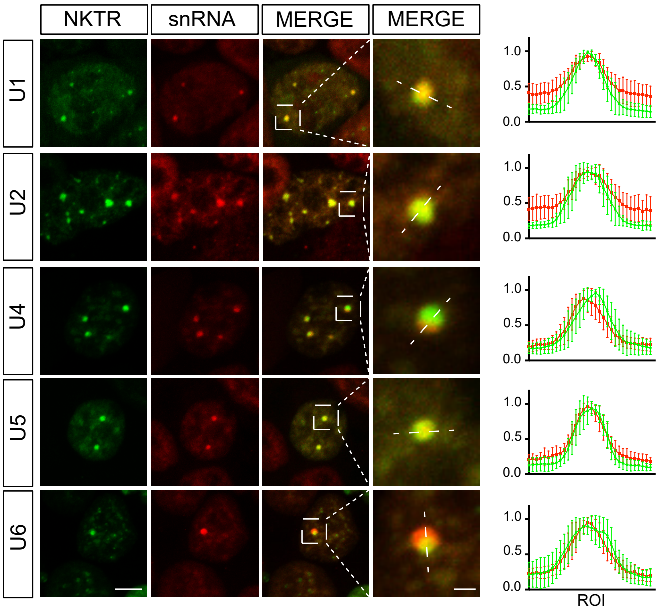

### Supplementary Figure5

**A**

P21 and P56 mice AS events

| Event types | | Total Events | | Significant Events | |
| --- | --- | --- | --- | --- | --- |
| | | P21 | P56 | P21 | P56 |
| Skipped exon(SE) | 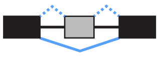 | 55333 | 59750 | 184 | 381 |
| Mutually exclusive Exons(MXE) | 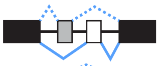 | 8502 | 9523 | 12 | 20 |
| Alternative 5’ splice site(A5SS) | 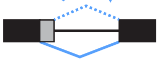 | 3200 | 3241 | 13 | 46 |
| Alternative 3’ splice site(A3SS) | 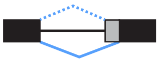 | 5533 | 5616 | 18 | 48 |
| Retained intron(RI) | 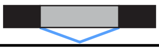 | 3800 | 3841 | 26 | 44 |
| Total | | 76368 | 81971 | 253 | 539 |

Significant events are based on FDR≤5% and $|\triangle\psi|>10\%$

**B**

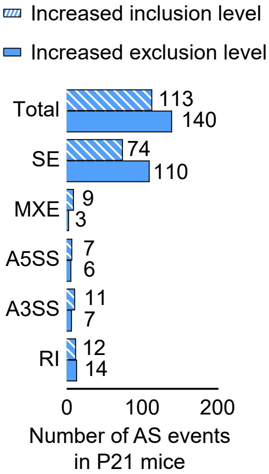


**C**

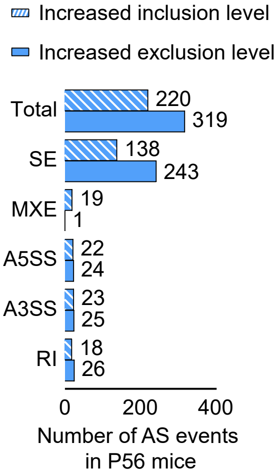


**D**

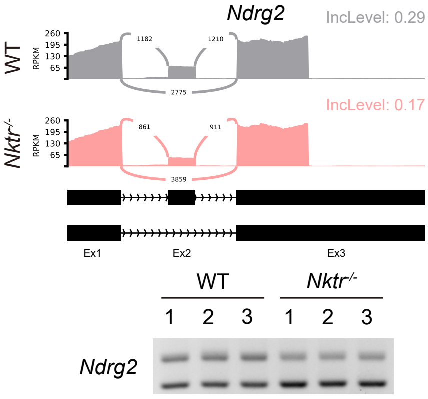


**E**

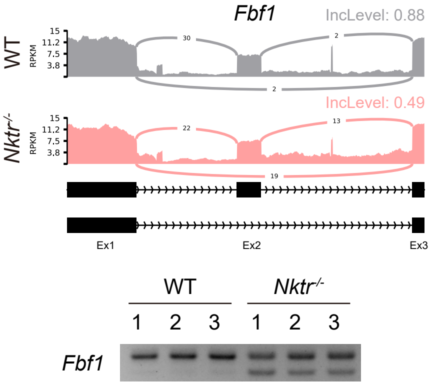


**F**

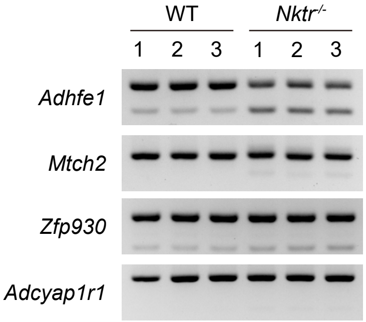


**G**

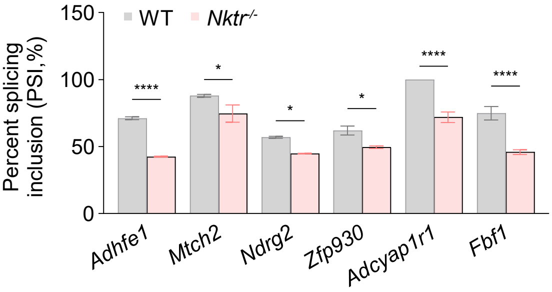


**H**

HEK293T

| Event types | | Total Events | Significant Events |
| --- | --- | --- | --- |
| Skipped exon(SE) | 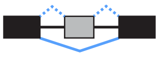 | 106189 | 1090 |
| Mutually exclusive Exons(MXE) | 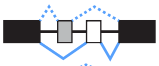 | 23863 | 252 |
| Alternative 5’ splice site(A5SS) | 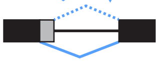 | 7367 | 106 |
| Alternative 3’ splice site(A3SS) | 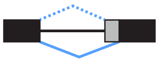 | 10763 | 123 |
| Retained intron(RI) | 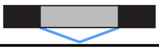 | 7186 | 125 |
| Total | | 155368 | 1696 |

Significant events are based on FDR≤5% and $|\triangle\psi|>10\%$

**I**

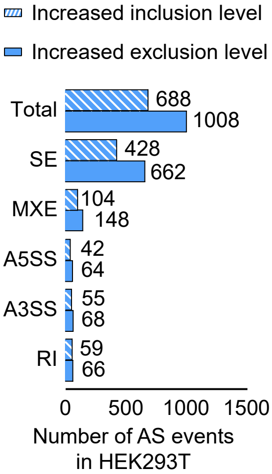


**J**

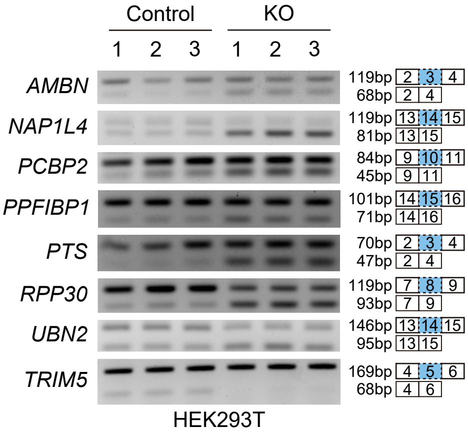


**K**

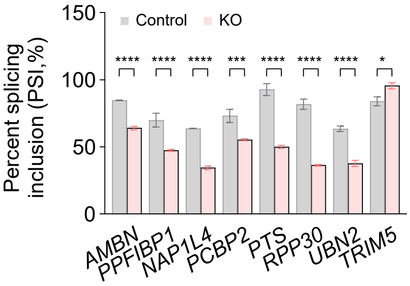


**L**

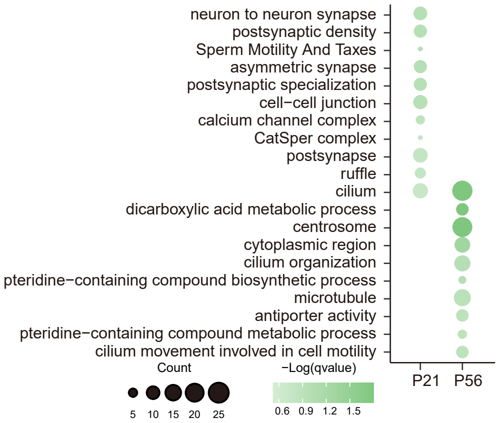
